# *Certainty-Severity-Celerity*: What Shapes Individuals’ Protective Behavior in Bacterial Epidemics?

**DOI:** 10.64898/2026.12.04.26369632

**Authors:** S Sujith, Gaurav Gupta, Aniruddha Deka, Samit Bhattacharyya

**Affiliations:** Disease Modelling Lab, Department of Mathematics, Shiv Nadar University, Dadri, UP - 201314, India; Department of Population Health and Pathobiology, North Carolina State University, Raleigh, North Carolina, USA

**Keywords:** Bacterial epidemics, Human Behaviour, Evolutionary Game Theory, Optimization

## Abstract

The control of bacterial infection rests on two interventions between which individuals may choose, preventive vaccination and reactive antibiotic treatment, yet that choice is made under systematic distortions of risk and time perception which standard epidemic models do not represent. We formulate an SVITR compartmental model coupled to replicator dynamics, in which individuals adopt vaccination, antibiotic treatment or no protection according to perceived payoffs, so that strategy frequencies and the epidemic evolve together. The payoffs incorporate three behavioral dimensions: Certainty, through a Prelec probability weighting function applied to the risks of severe disease and death; Severity, through the losses attached to those outcomes; and Celerity, through hyperbolic discounting of costs and benefits realised at different delays. Equilibrium analysis yields four families of disease–free states, of which only the state where the entire population forgoes protection admits stability, and then only when the control reproduction number lies below unity. The remaining families are unstable for all admissible parameters, since protection is costly but confers no benefit while infection is absent. Numerical continuation of the coupled system reveals a sharp transition from a vaccination–dominated to an antibiotic–dominated regime when probability weighting and present bias increase together, the antibiotic–dominated regime occupying the corner of parameter space in which both distortions are strong. The transition persists when antibiotic treatment is assumed the more costly strategy, and the antibiotic dominated regime sustains a substantially larger cumulative burden of severe disease, mortality and resistance. Behavioral distortion alone can therefore reverse the ranking of interventions that relative costs would predict, so that correcting economic incentives need not restore vaccination uptake unless the underlying biases are addressed.

## 1. Introduction

Bacterial infections remain one of the leading causes of morbidity and mortality worldwide, and were associated with an estimated 7.7 million deaths in 2019 (GBD 2019 Antimicrobial Resistance Collaborators, 2022; Antimicrobial Resistance Collaborators, 2022). Antibiotics have been the primary means of control, and their availability has dramatically reduced the mortality from bacterial disease over the past century (Hutchings et al., 2019). However, the extensive and often inappropriate use of antibiotics has led to the emergence and spread of antimicrobial resistance (AMR) in bacteria, which now threatens the effectiveness of treatment for many common infections (Prestinaci et al., 2015).

The success of biomedical interventions such as vaccination and antimicrobial therapy depends on individuals’ decisions to use them, and these decisions change with how individuals perceive the risk of infection (Brewer et al., 2007; Funk et al., 2010; Deka et al., 2024a). For bacterial infections, this is evident in both vaccination and antibiotic use. In several countries, including the United Kingdom, Sweden and Japan, anti-vaccine movements targeting the whole-cell pertussis vaccine during the 1970s and 1980s led to declines in vaccine uptake, and pertussis incidence was 10 to 100 times higher in these countries than in those where high coverage was maintained (Gangarosa et al., 1998; Baker, 2003; Kanai, 1980). Antibiotic use is similarly shaped by perception rather than by clinical need alone. Antibiotics are frequently used for illnesses that do not require them, often obtained without a prescription (Morgan et al., 2011; Wagner et al., 2020). Hence, behavioral changes can greatly influence the outbreak pattern, and individual choice is an important component in controlling bacterial infections (Funk et al., 2010; Bauch and Galvani, 2013; Deka et al., 2020). When both interventions are available, individuals decide whether to vaccinate before exposure and whether to use antibiotics once infected, and these decisions depend on how they perceive the risk of infection, the severity of the disease, and the costs and benefits of each intervention Strickland et al. (2022); Deka and Bhattacharyya (2022). A growing body of work in mathematical epidemiology has therefore emphasized that disease dynamics and human behavior are intrinsically coupled, with behavioral adaptation acting as an important feedback mechanism that shapes epidemic progression and intervention effectiveness (Funk et al., 2010; Verelst et al., 2016; Wang et al., 2016; Manfredi and d’Onofrio, 2013; Srivastav et al., 2026). Game-theoretic models allowed vaccination decisions to evolve according to perceived costs and benefits, and have shown how free-riding, vaccine scares and delayed vaccination emerge from individual choice (Bauch and Earn, 2004; Bauch, 2005; Bhattacharyya and Bauch, 2011; Bauch and Bhattacharyya, 2012; Reluga et al., 2006; Deka et al., 2024b). Mathematical models of AMR have examined how antibiotic use drives the emergence and spread of resistant strains, and how vaccination can reduce this burden (Atkins et al., 2018; Kim et al., 2023; Olesen, 2022). However, in those models, antibiotic use is typically treated as a fixed rate rather than as an individual decision. Yet antibiotic use has the structure of a social dilemma: each individual benefits from treatment, while the cost of resistance is shared by the population (Colman et al., 2019). Only a few studies have modeled antibiotic use as an adaptive behavior (Malik et al., 2022; Böhm et al., 2022; Weaver et al., 2024), and the joint choice between preventive vaccination and reactive antibiotic treatment has not been examined within a behavioral framework.

Existing models continue to assume that individuals behave as perfectly rational decision-makers who objectively evaluate probabilities and future outcomes according to the principles of expected utility theory Bauch and Earn (2004); Deka et al. (2020); Bhattacharyya and Bauch (2011). However, individuals do not perceive probabilities as they are, but distort them systematically, so that the same objective risk may feel larger or smaller than it actually is (Kahneman and Tversky, 1979; Tversky and Kahneman, 1992; Prelec, 1998). Moreover, individuals give disproportionate weight to immediate outcomes and discount delayed ones, a tendency known as present bias (Ainslie, 1975; Laibson, 1997; Frederick et al., 2002). In the context of epidemic decision-making, individuals weigh the potential consequences of their choices along three dimensions: how likely these consequences are to occur (*certainty*), how serious they are (*severity* ), and how soon they occur (*celerity*). Each dimension is perceived subjectively rather than objectively. With respect to certainty, prospect theory showed that individuals do not evaluate objective probabilities linearly but systematically distort them, overweighting unlikely events and underweighting moderate to highly probable ones (Kahneman and Tversky, 1979; Tversky and Kahneman, 1992); Prelec (1998) later derived an axiomatically grounded probability weighting function that reproduces this characteristic. Severity captures the perceived magnitude of the health consequences associated with infection, treatment, or vaccination. Rather than being evaluated in absolute terms, these outcomes are judged relative to a reference point, with losses weighing more heavily than equivalent gains and sensitivity diminishing as their magnitude grows (Kahneman and Tversky, 1979; Tversky and Kahneman, 1992). Finally, celerity describes the influence of timing on decision-making: individuals discount delayed rewards and losses in a hyperbolic or quasi-hyperbolic rather than exponential manner, thereby assigning disproportionate weight to immediate outcomes (Ainslie, 1975; Mazur, 1987; Laibson, 1997; Frederick et al., 2002).

In this work, we develop an SVITR epidemic model coupled with an evolutionary behavioral dynamics framework to understand how individuals’ perceptions of risk and time influence their choice between vaccination and antibiotic treatment. Individuals choose among three strategies (vaccination, reliance on antibiotic treatment, or no protection) and update their choices through replicator dynamics according to perceived payoffs that incorporate certainty, severity, and celerity. Certainty is modelled through the Prelec probability weighting function; severity through the perceived losses associated with infection, disease progression, and intervention costs; and celerity through hyperbolic discounting. The resulting framework allows behavioral preferences and epidemic dynamics to co-evolve: perceived payoffs shape strategy adoption, which in turn alters transmission and thereby feeds back into perceived risk thereby providing a richer representation of how these three behavioral dimensions influence intervention uptake, treatment behavior and disease transmission.

## 2. Model formulation

We couple an epidemiological model of bacterial transmission with a behavioral model of individual choice.

### 2.1. Epidemiological dynamics

The population is divided into five compartments: susceptible (*S*), vaccinated (*V* ), infected and untreated (*I*), infected and treated with antibiotics (*T* ), and recovered (*R*), with *S* + *V* + *I* + *T* + *R* = 1. The dynamics are given by

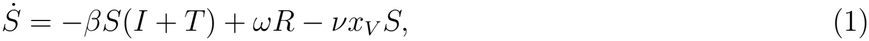

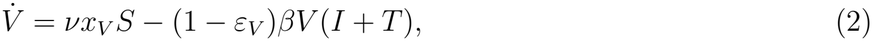

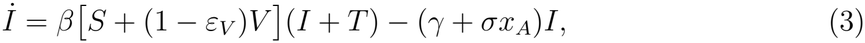

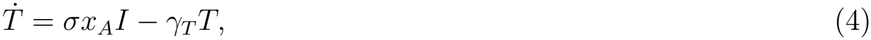

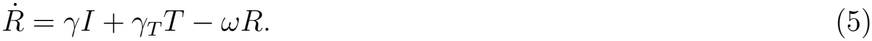

Susceptible individuals become infected at rate *β*(*I* +*T* ), as untreated and treated individuals are assumed to transmit equally. Susceptible individuals move to the vaccinated class at rate *νx*_*V*_, where *ν* is the per-capita vaccination rate. Vaccinated individuals are infected at the reduced rate (1 − *ε*_*V*_ )*β*(*I* + *T* ), where *ε*_*V*_ ∈ [0, 1] is the vaccine efficacy, ranging from a completely ineffective (*ε*_*V*_ = 0) to a perfectly protective vaccine (*ε*_*V*_ = 1). Infected individuals either recover naturally at rate *γ*, or use antibiotics for treatment at rate *σx*_*A*_ and recover at the rate *γ*_*T*_ ≥ *γ*. Recovered individuals lose immunity and return to the susceptible class at rate *ω*. The model structure is shown in Figure 1, and the parameters are summarised in Table 2.

**Figure 1:**
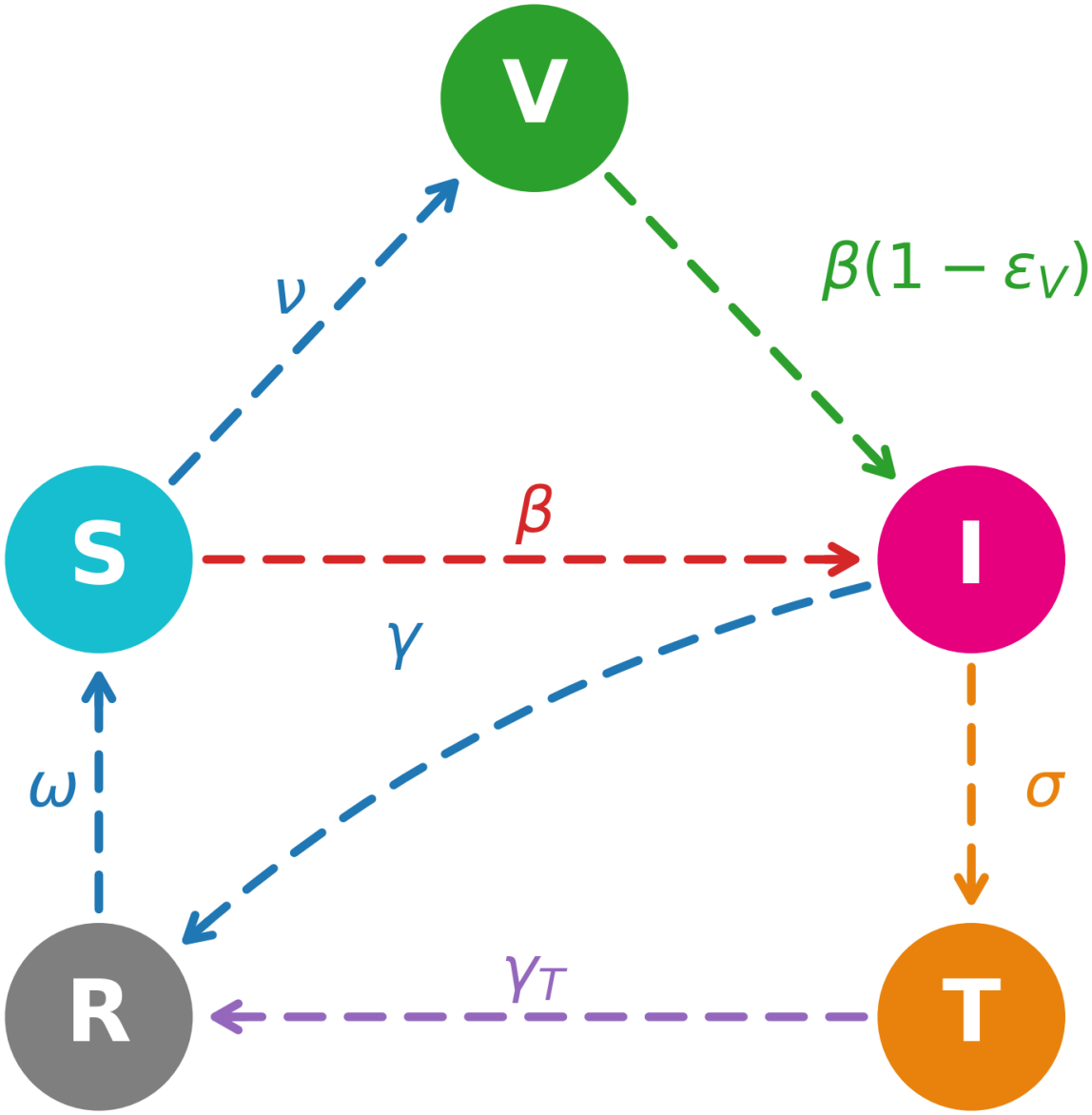
Flow diagram of the SVITR compartmental model. Arrows indicate transitions between compartments. Here *β* is the transmission rate, *ν* the vaccination rate, *ε*_*V*_ the vaccine efficacy, *σ* the antibiotic treatment rate, *γ* the natural recovery rate, *γ*_*T*_ the recovery rate under treatment, and *ω* the rate of waning immunity.

### 2.2. behavioral mechanisms

Individuals choose among strategies according to their perceived payoffs, which incorporate the three behavioral dimensions severity, certainty and celerity. Severity enters through the losses associated with severe disease and death, while certainty and celerity are captured by two mechanisms of bounded rationality: probability weighting and hyperbolic discounting.

#### Probability weighting (certainty)

Let *π*_*S*_ denote the probability of developing severe disease upon infection, and *π*_*D*_ the probability of death given severe disease. Vaccination and antibiotic treatment reduce the probability of severe disease to

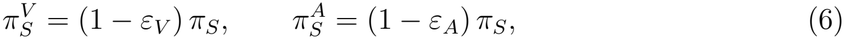

where *ε*_*A*_ ∈ [0, 1] is the efficacy of antibiotic treatment against severe disease. We assume that the probability of death given severe disease, *π*_*D*_, does not depend on the strategy adopted. Individuals do not perceive these probabilities objectively. Following Prelec (1998), an objective probability *p* ∈ (0, 1] is perceived as

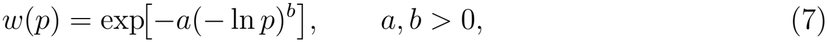

where *a* controls the degree of distortion and *b* the shape of the weighting curve. For *b <* 1, small probabilities are overweighted and large ones underweighted, consistent with prospect theory (Kahneman and Tversky, 1979; Tversky and Kahneman, 1992). For *b >* 1, small probabilities are underweighted, as observed when individuals learn about risks from experience rather than description (Hertwig et al., 2004). Individuals therefore perceive the probabilities of severe disease and death as 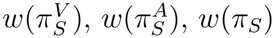, *w*(*π*_*S*_) and *w*(*π*_*D*_).

#### Hyperbolic discounting (celerity)

Individuals discount each cost or loss according to the delay *τ* before it is experienced, using the hyperbolic discount function

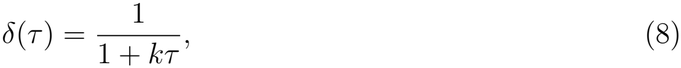

where *k >* 0 measures the degree of present bias, with larger *k* implying stronger discounting of delayed outcomes. We associate a characteristic delay with each outcome: *τ*_*V*_ for vaccine side effects, *τ*_*A*_ for antibiotic side effects, *τ*_*S*_ for the onset of severe disease, and *τ*_*D*_ for death with :

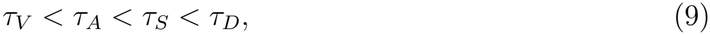

since vaccine side effects are almost immediate, antibiotic side effects appear over days, severe disease develops over weeks, and death is the most delayed outcome. Stronger present bias therefore discounts the risks of severe disease and death more heavily than the immediate cost of vaccination, biasing individuals towards reactive rather than preventive protection.

### 2.3. Strategy payoffs and replicator dynamics

The perceived payoff of each strategy combines its direct cost with the expected loss from infection, evaluated through the distorted probabilities and discounted delays above. The exposure to infection is *η*_*V*_ = (1 − *ε*_*V*_ )(*I* + *T* ) for vaccinated individuals and *η* = *I* + *T* for others. Writing the discounted loss from severe disease as

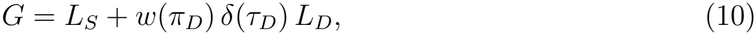

where *L*_*S*_ and *L*_*D*_ are the losses from severe disease and death (*L*_*D*_ *> L*_*S*_), the payoffs are

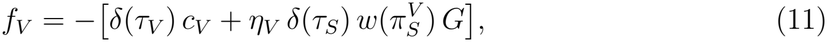

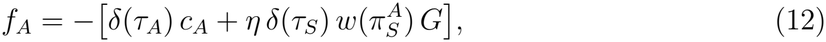

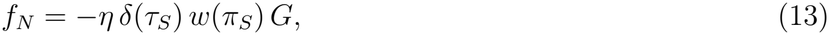

where *c*_*V*_ and *c*_*A*_ are the costs of adopting each strategy, such as side effects, incurred after the delays *τ*_*V*_ and *τ*_*A*_. We assume that individuals who rely on antibiotics anticipate this cost when choosing their strategy, regardless of whether they are later infected. The fractions of the population inclined to vaccinate, to rely on antibiotics and to remain unprotected, *x*_*V*_, *x*_*A*_ and *x*_*N*_ (*x*_*V*_ + *x*_*A*_ + *x*_*N*_ = 1), evolve according to the replicator dynamics

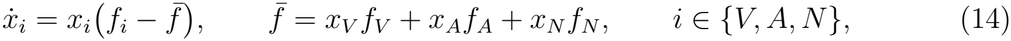

so that strategies with above-average perceived payoff increase in frequency.

### 2.4. Social burden

Individuals choose strategies according to perceived payoffs, but their choices have consequences for the whole population. In particular, antibiotic use contributes to the emergence and spread of antimicrobial resistance, imposing a cost on others. We assume that this cost increases nonlinearly with antibiotic use,

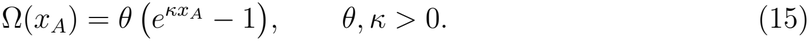

The incidence of severe disease and of death are

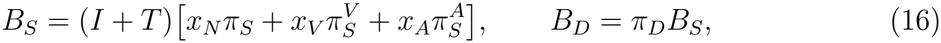

and the cumulative social burden over a time horizon [0, *T*_*f*_ ] is

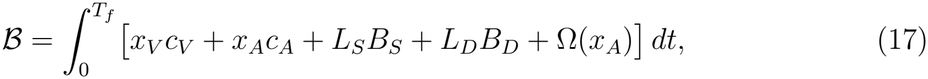

which accounts for the costs of vaccination and antibiotic treatment (*c*_*V*_ and *c*_*A*_ per individual), the burden of severe disease and death, and the cost of resistance. Because individuals act on distorted perceptions rather than objective outcomes, the strategy distribution reached through the replicator dynamics need not minimise *B*. This gap between individual choice and population outcome can result in under-vaccination, excessive antibiotic use and the accumulation of resistance.

## 3. Analysis of model

We summarise here the main analytical results. Detailed derivations, Jacobian matrices and eigenvalue calculations are provided in the Supplementary Information (SI).

### 3.1. Control reproduction number

Using the next-generation matrix method (SI, Section S1), the control reproduction number at a disease-free state (*S*^*^, *V* ^*^) with antibiotic inclination 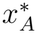 is

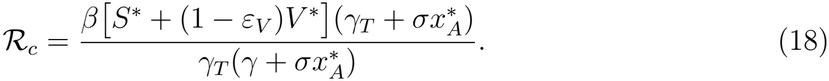

The term *β*[*S*^*^ + (1 − *ε*_*V*_ )*V* ^*^] is the effective force of infection, accounting for vaccine protection. The second factor captures the effect of antibiotic treatment, which shortens the infectious period when *γ*_*T*_ *> γ*. At *DFE*_1_ and *DFE*_3_, where no one is inclined to use antibiotics 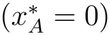, *R*_*c*_ reduces to *β*[*S*^*^ + (1 − *ε*_*V*_ )*V* ^*^]*/γ*.

### 3.2. Disease-free equilibria and their stability

In the absence of infection and treatment with antibiotics (*I* = *T* = 0), the perceived payoffs reduce to the costs of protection,

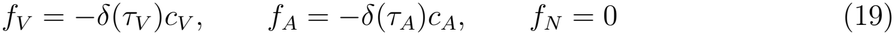

The model admits four types of disease-free equilibria, summarised in Table 1.

**Table 1:** Disease-free equilibria, written as (*S, V, I, T, R, x*_*V*_, *x*_*A*_, *x*_*N*_ ), and their local stability. Derivations are given in SI, Section S2.

| Equilibrium | Value | Stability |
|---|---|---|
| *DFE*<sub>1</sub>: no protection | (*p*, 1 − *p*, 0, 0, 0, 0, 0, 1), *p* ∈ [0, 1] | Stable if ℛ<sub>*c*</sub>(*p*) < 1 |
| *DFE*<sub>2</sub>: antibiotic reliance | (*p*, 1 − *p*, 0, 0, 0, 0, 1, 0), *p* ∈ [0, 1] | Always unstable |
| *DFE*<sub>3</sub>: full vaccination | (0, 1, 0, 0, 0, 1, 0, 0) | Always unstable |
| *DFE*<sub>4</sub>: vaccination and antibiotics | (0, 1, 0, 0, 0, *p*, 1 − *p*, 0), *p* ∈ (0, 1) | Always unstable (exists only if *f*<sub>*V*</sub> = *f*<sub>*A*</sub>) |

**Table 2:** Parameter values used in the simulations.

| Parameter | Description | Value |
|---|---|---|
| *β* | Transmission rate | 0.833 |
| *γ* | Natural recovery rate | 0.1 |
| *γ<sub>T</sub>* | Recovery rate under antibiotic treatment | 0.4 |
| *σ* | Rate of starting antibiotic treatment | 1.0 |
| *ν* | Vaccination rate | 1.0 |
| *ω* | Rate of loss of immunity | 0.3 |
| *ε<sub>V</sub>* | Vaccine efficacy | 0.83 |
| *ε<sub>A</sub>* | Antibiotic efficacy against severe disease | 0.8 |
| *π<sub>S</sub>* | Probability of severe disease upon infection | 0.4 |
| *π<sub>D</sub>* | Probability of death given severe disease | 0.15 |
| *c<sub>V</sub>* | Cost of vaccination | 1.3 |
| *c<sub>A</sub>* | Cost of antibiotic treatment | 1.6 |
| *L<sub>S</sub>* | Loss from severe disease | 40 |
| *L<sub>D</sub>* | Loss from death | 90 |
| *τ<sub>V</sub>*, *τ<sub>A</sub>* | Delay to cost of vaccination, antibiotic treatment | 0.1, 0.3 |
| *τ<sub>S</sub>*, *τ<sub>D</sub>* | Delay to severe disease, death | 0.8, 1.2 |
| *a* | Probability-weighting parameter (certainty) | 0.1–2 |
| *b* | Shape of the weighting function | 1.5 |
| *k* | Present-bias parameter (celerity) | 0.1–2 |
| *θ*, *κ* | Scale and growth of the cost of resistance | 1.0, 1.0 |
| *T<sub>f</sub>* | Time horizon for the cumulative burden (days) | 600 |

Only the equilibrium in which the entire population chooses no protection (*DFE*_1_) can be stable, and only when *R*_*c*_(*p*) = *β*[*p* + (1 − *ε*_*V*_ )(1 − *p*)]*/γ <* 1. The remaining equilibria are unstable for all parameter values, regardless of whether infection can invade. This is because protection carries a cost but no perceived benefit when infection is absent, so the no-protection strategy always has a higher payoff and invades. Full vaccination (*DFE*_3_), which may prevent infection epidemiologically when *β*(1 − *ε*_*V*_ ) *< γ*, cannot be sustained behaviorally. Hence, preventing invasion of infection (*R*_*c*_ *<* 1) and sustaining protective behavior are distinct conditions. For the parameter values used in our simulations, *β*(1 − *ε*_*V*_ ) *> γ*, so no disease-free equilibrium is stable and the system converges to an endemic state.

### 3.3. Endemic equilibria and behavioral thresholds

At an endemic equilibrium, the epidemiological variables can be expressed in terms of the total infected fraction *Q* = *I* + *T* and the strategy frequencies, reducing the equilibrium conditions to a single relation *F* (*Q, x*_*V*_, *x*_*A*_) = 0 (SI, Section S3). The behavioral conditions then require that any strategy present in the population has the same perceived payoff as the population average.

The payoff gains of the protective strategies relative to no protection are

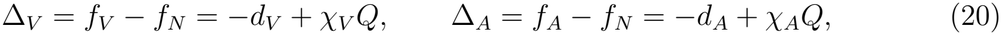

where *d*_*V*_ = *δ*(*τ*_*V*_ )*c*_*V*_ and *d*_*A*_ = *δ*(*τ*_*A*_)*c*_*A*_ are the discounted costs of protection, and

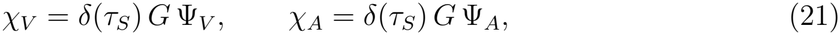

with 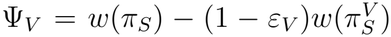 and 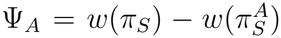 the perceived reductions in the risk of severe disease. Each protective strategy therefore becomes worthwhile only when infection exceeds a threshold. Vaccination and no protection coexist at

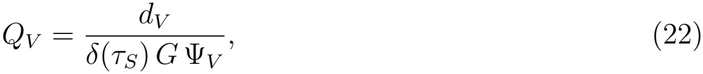

antibiotic reliance and no protection at

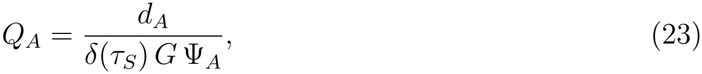

and vaccination and antibiotic reliance at

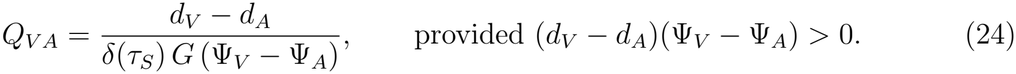

These thresholds express the infection level required to make each form of protection attractive, in terms of the three behavioral dimensions. A protective strategy requires a higher level of infection to be adopted when its cost is high, when the perceived benefit of avoiding severe disease (Ψ_*V*_ or Ψ_*A*_) is small, or when the losses from severe disease and death (*G*) are perceived as low. The thresholds also explain how present bias favours antibiotic reliance. The ratio

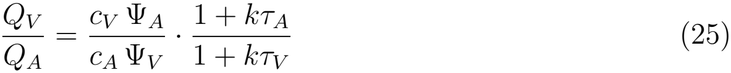

increases with the present-bias parameter *k*, since *τ*_*A*_ *> τ*_*V*_ . As present bias strengthens, vaccination therefore requires a relatively higher level of infection than antibiotic treatment before it becomes attractive, because its cost is incurred sooner. The probability-weighting parameters *a* and *b* act through Ψ_*V*_ and Ψ_*A*_, changing the perceived benefit of each intervention in reducing severe disease.

### 3.4. Bifurcation structure

We examined whether behavioral feedback can produce a backward bifurcation, in which an endemic equilibrium coexists with a stable disease-free state below *R*_*c*_ = 1. Centre-manifold analysis at the unvaccinated disease-free equilibrium *DFE*_1_ (with *p* = 1) shows that the bifurcation at *R*_*c*_ = 1 is forward (transcritical) and that the behavioral parameters *a, b* and *k* do not affect its direction, since the protective strategies are locally stable at zero frequency (SI, Section S4). Moreover, since *γ*_*T*_ ≥ *γ*, the total infected fraction satisfies 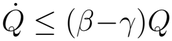, so no endemic equilibrium exists when *β < γ*. A classical backward bifurcation is therefore excluded.

Away from the disease-free state, we examined whether endemic equilibria can undergo a saddle-node bifurcation on each behavioral face (SI, Section S5),the equilibrium relation is monotone in the strategy frequency (for the latter, provided *γ*_*T*_ *> γ*), so no saddle-node can occur. Only on the vaccination–antibiotic face, where individuals compare the two protective strategies directly, can a saddle-node occur. The conditions for this depend explicitly on *a, b* and *k* through *Q*_*V A*_ (SI, Section S6). Such a saddle-node at *R*_*c*_ *<* 1 would allow an endemic state to coexist with a stable disease-free state, driven entirely by behavioral feedback.

Numerically, we find such a saddle-node at parameter values with *R*_*c*_ *>* 1, where it produces bistability between two endemic behavioral states rather than coexistence with the disease-free state (Section 3.5, Figure 2).

**Figure 2:**
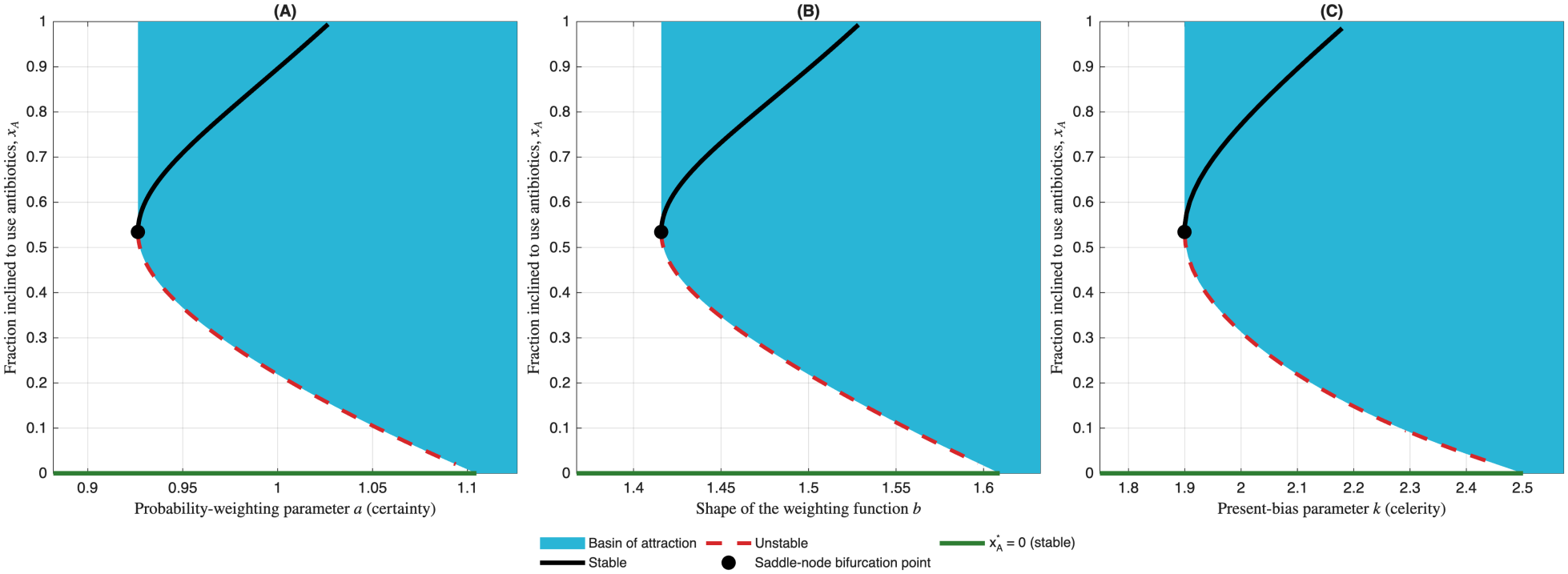
Bifurcation diagrams of the equilibrium fraction inclined to use antibiotics, 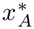, with respect to (A) the probability-weighting parameter *a*, (B) the shape of the weighting function *b*, and (C) the present-bias parameter *k*. Black solid curves show stable antibiotic-dominated equilibria, red dashed curves show unstable equilibria, and the green line shows the stable state without antibiotic reliance, 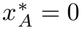. Black dots mark the saddle-node bifurcations. The shaded region is the basin of attraction of the antibiotic-dominated state. In each panel, the remaining parameters are fixed.

### 3.5. Bistability between vaccination and antibiotic reliance

To understand the sharp transition between the two regimes in Figure 5, we continued the endemic equilibria numerically in each behavioral parameter (Figure 2). For weak bias, the only stable state is the one without antibiotic reliance, 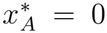. As *a* increases, a stable antibiotic-dominated branch appears through a saddle-node bifurcation at *a* ≈ 0.93 (Figure 2A), together with an unstable branch that separates the basins of attraction of the two stable states. The unstable branch decreases with *a* and meets *x*_*A*_ = 0 at *a* ≈ 1.10, beyond which the state without antibiotic reliance loses stability and the antibiotic-dominated state is the only attractor. The same structure occurs in the shape parameter *b*, with the saddle-node at *b* ≈ 1.42 and bistability up to *b* ≈ 1.61 (Figure 2B), and in the present-bias parameter *k*, with the saddle-node at *k* ≈ 1.90 and bistability up to *k* ≈ 2.50 (Figure 2C).

Within the bistable window, the long-term outcome depends on the initial behavior of the population. If the initial fraction inclined to use antibiotics lies above the unstable branch, the population settles in the antibiotic-dominated state; otherwise, antibiotic reliance dies out. The window is narrow in each parameter, and within it, the higher the initial antibiotic inclination, the weaker the bias needed for the population to settle in the antibiotic-dominated state. Once a population has shifted to antibiotic reliance, reducing the bias back below the threshold at which the shift occurred need not restore vaccination: the bias must fall below the saddle-node value.

## 4. Numerical Analysis

All simulations were performed in Python. The system of ordinary differential equations was defined using PyRates (v1.0.10; Gast et al., 2019, 2023), and numerical continuation of equilibria was carried out via PyCoBi (v0.8.9; Gast, 2025), a Python interface to the continuation and bifurcation software AUTO-07p (v0.9.3, Doedel et al., 2007). Figures were produced using Matplotlib.

We solved the model numerically for 600 days, by which time the system had reached equilibrium, and recorded the final values of all variables. The baseline parameter values are given in Table 2. To focus on the role of behavior, we fixed the epidemiological parameters and varied the two behavioral parameters of main interest: the probability-weighting parameter *a* (certainty) and the present-bias parameter *k* (celerity), each over the range 0.1 ≤ *a, k* ≤ 2, with *b* = 1.5. At baseline, antibiotic treatment is more costly than vaccination (*c*_*A*_ = 1.6, *c*_*V*_ = 1.3). We assumed that the epidemic starts with a small fraction of infected individuals and no vaccinated, treated or recovered individuals, (*S, V, I, T, R*)(0) = (0.9, 0, 0.1, 0, 0), and that the population is initially divided among the three strategies, (*x*_*V*_, *x*_*A*_, *x*_*N*_ )(0) = (0.3, 0.4, 0.3).

### 4.1. Sensitivity analysis

To identify which parameters most influence the spread of infection, we performed a sensitivity analysis of the control reproduction number *R*_*c*_. We used the normalised forward sensitivity index,

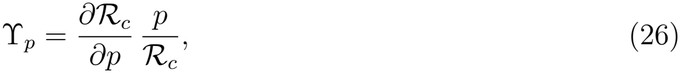

which gives the percentage change in *R*_*c*_ when a parameter *p* increases by 1%. A positive index means that increasing the parameter increases *R*_*c*_, while a negative index means that it decreases *R*_*c*_. We evaluated the indices at full vaccination coverage and full antibiotic uptake, (*S*^*^, *V* ^*^) = (0, 1) and 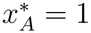, where the *R*_⌋_ is given in 18 using the baseline parameter values in Table 2, for which *R*_*c*_ ≈ 0.45.

The sensitivity indices are shown in Figure 3. Vaccine efficacy *ε*_*V*_ has by far the strongest effect on 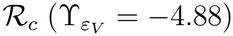: a 1% increase in vaccine efficacy reduces *R*_*c*_ by almost 5%. The transmission rate *β* is the only parameter that increases *R*_*c*_ (Υ_*β*_ = 1). The recovery rate under treatment *γ*_*T*_ has a moderate effect 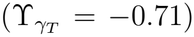, followed by the treatment rate and antibiotic uptake 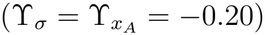, while the natural recovery rate *γ* has little effect (Υ_*γ*_ = −0.09). Antibiotic treatment reduces *R*_*c*_ only because treated individuals recover faster than untreated individuals (*γ*_*T*_ *> γ*).

**Figure 3:**
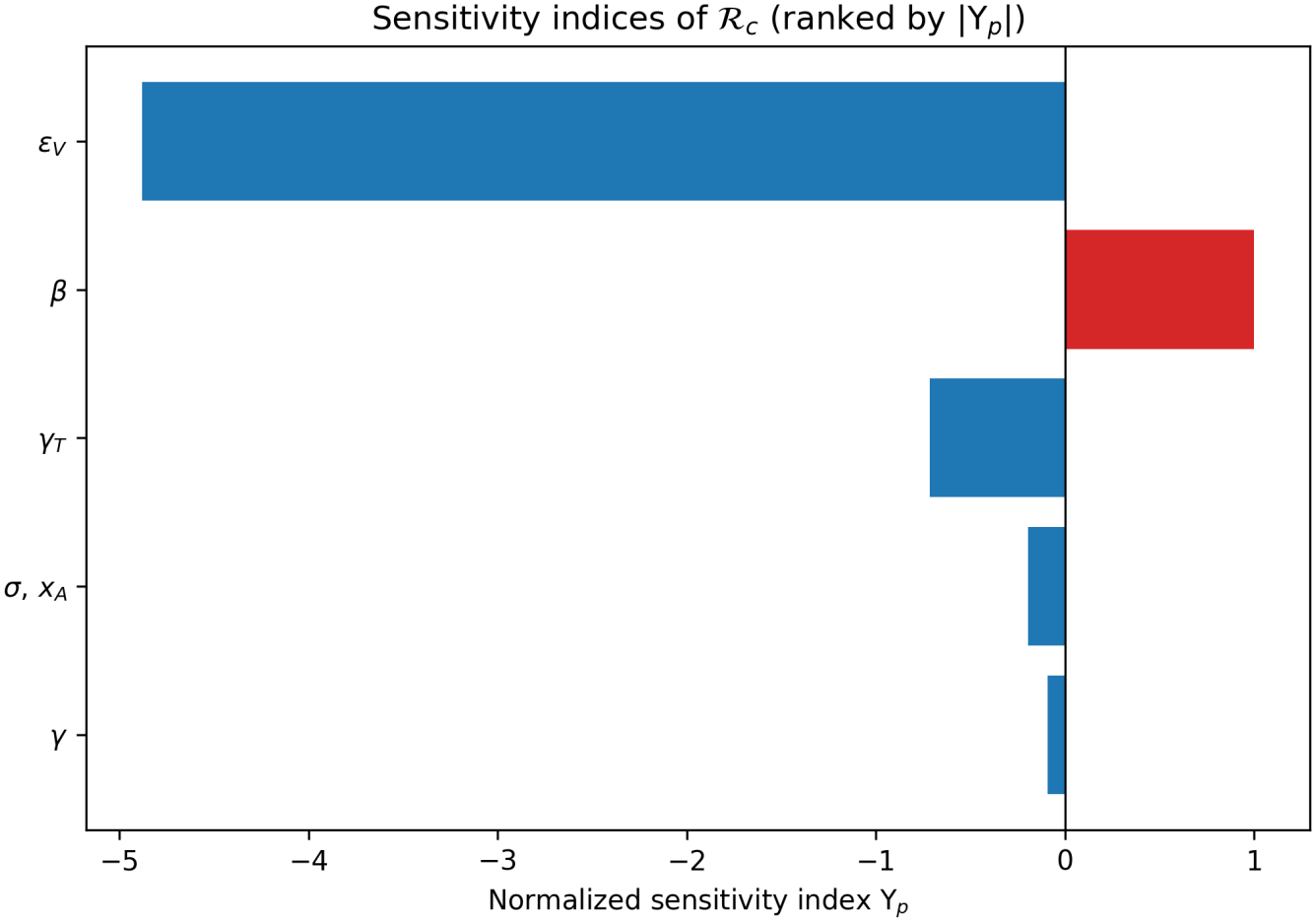
Normalised forward sensitivity indices of *R*_*c*_, ranked by magnitude. Blue bars indicate parameters that reduce *R*_*c*_, and the red bar indicates the parameter that increases it. Indices are evaluated at (*S*^*\**^, *V* ^*\**^) = (0, 1) and 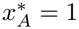, with *β* = 0.833, *γ* = 0.1, *γ*_*T*_ = 0.4, *σ* = 1 and *ε*_*V*_ = 0.83.

We further examined how *R*_*c*_ changes with the two most influential parameters (Figure 4). As vaccine efficacy increases, a higher transmission rate is required for infection to persist (Figure 4A). The threshold *R*_*c*_ = 1 rises steeply when *ε*_*V*_ exceeds about 0.6, indicating that a highly effective vaccine can control transmission even when *β* is large. Similarly, *R*_*c*_ decreases as the recovery rate under treatment increases (Figure 4B), with the largest reduction occurring at low values of *γ*_*T*_ . Together, these results show that vaccine efficacy is the most effective lever for controlling transmission, and that antibiotic treatment contributes mainly by shortening the infectious period.

**Figure 4:**
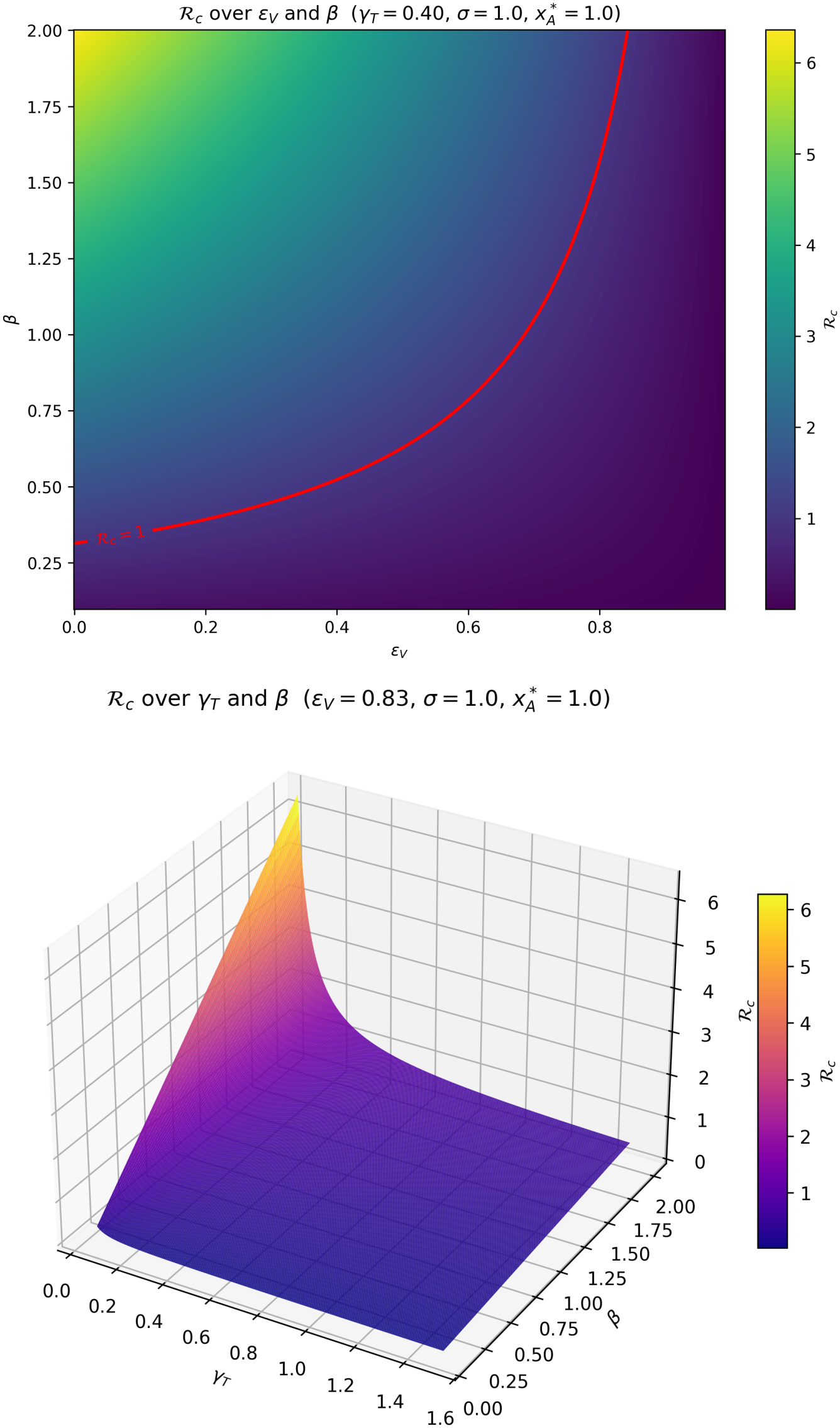
Control reproduction number *R*_*c*_ as a function of (A) vaccine efficacy *ε*_*V*_ and transmission rate *β*, and (B) recovery rate under treatment *γ*_*T*_ and transmission rate *β*. In (A), the red curve marks the threshold *R*_*c*_ = 1. Other parameters are fixed at 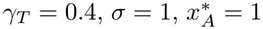 in (A), and 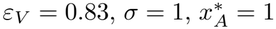 in (B).

**Figure 5:**
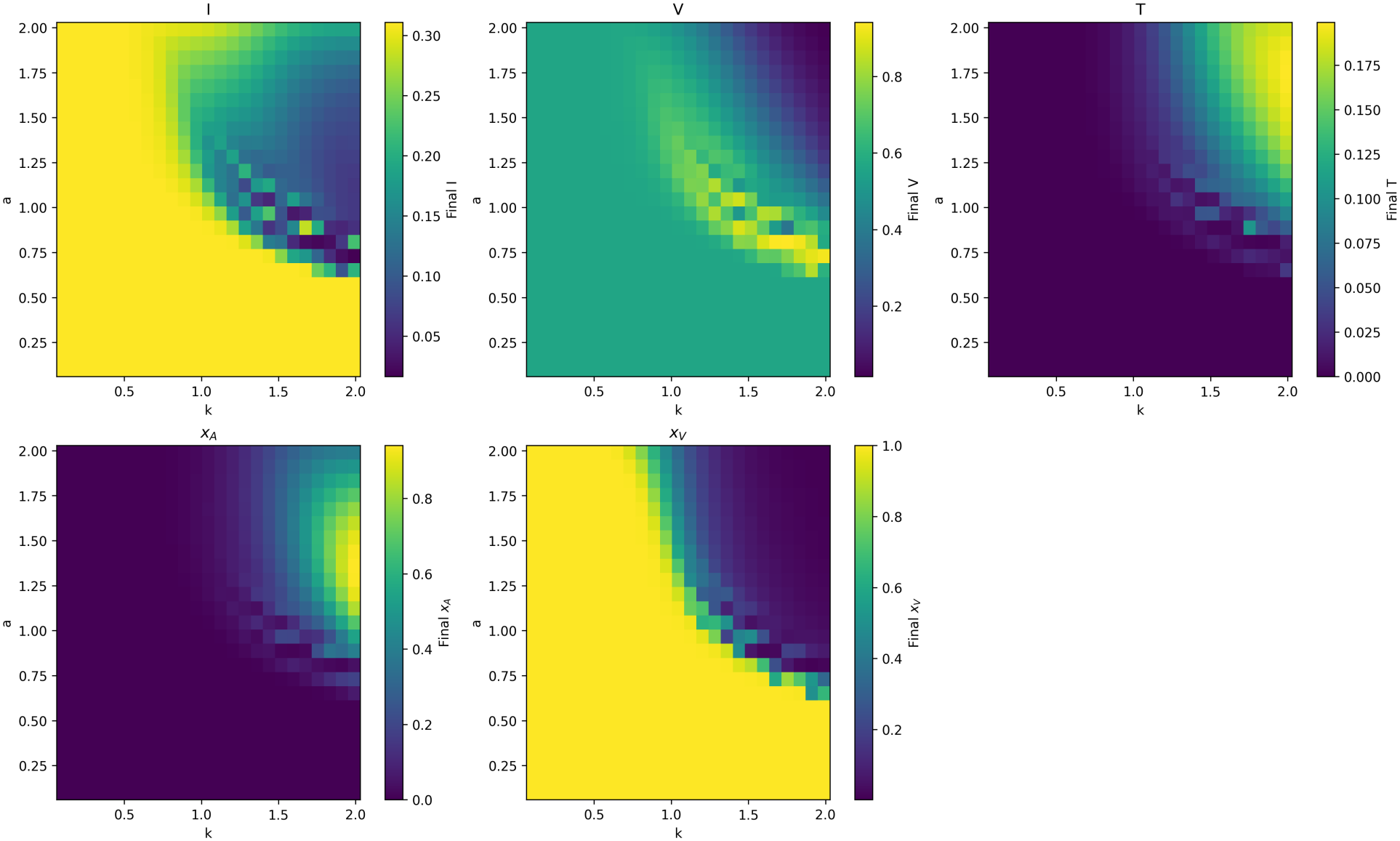
Equilibrium values of (A) untreated infected individuals *I*, (B) vaccinated individuals *V*, (C) treated individuals *T*, (D) the proportion inclined to rely on antibiotics *x*_*A*_, and (E) the proportion inclined to vaccinate *x*_*V*_, across the probability-weighting parameter *a* and the present-bias parameter *k*. Other parameters are given in Table 2.

### 4.2. behavioral regimes

Figure 5 shows the equilibrium state of the population across the (*a, k*) plane. Two distinct regimes emerge. When either bias is weak, the population is dominated by vaccination: almost all individuals are inclined to vaccinate (*x*_*V*_ ≈ 1, Figure 5E), and no one relies on antibiotics (Figure 5D). When both biases are strong, in the upper-right corner of the plane, the population shifts towards antibiotic reliance: *x*_*A*_ increases up to about 0.9 (Figure 5D), vaccine uptake falls sharply (Figure 5B,E), and infected individuals move from the untreated to the treated class (Figure 5A,C). The transition between the two regimes is sharp, and occurs only when both *a* and *k* are large. For low values of *a*, the population continues to vaccinate even under strong present bias.

This shift reflects the combined effect of the two biases. Larger values of *a* reduce the perceived probabilities of severe disease and death, which weakens the perceived benefit of protection. Stronger present bias (larger *k*) reduces the weight given to outcomes that occur later. Because the cost of vaccination is incurred almost immediately, whereas the cost of relying on antibiotics is incurred later (*τ*_*A*_ *> τ*_*V*_ ), present bias discounts the cost of antibiotic reliance more strongly and makes vaccination relatively less attractive than antibiotic treatment. This is consistent with the analytical result in Section 3, where the infection level required for vaccination to be adopted increases relative to that for antibiotic treatment as *k* increases (25). Notably, the antibiotic-dominated regime emerges even though antibiotics are more costly than vaccination (*c*_*A*_ *> c*_*V*_ ), indicating that behavioral biases alone can override the cost advantage of vaccination.

### 4.3. Disease burden

Figure 6 shows the cumulative population burden *B* (17) across the same (*a, k*) plane. The burden is lowest when both biases are weak and vaccination dominates, and increases as either bias strengthens. The highest burden, nearly three times the lowest, occurs when both *a* and *k* are large, in the same region where the population shifts to antibiotic reliance (Figure 5). Since the burden is measured in arbitrary units, we focus on its relative changes rather than its absolute values. These results show that choices which appear favourable to individuals under biased perception can lead to worse outcomes for the population. Individuals in the antibiotic-dominated regime avoid the immediate cost of vaccination, but the population as a whole experiences more severe disease, more deaths and a higher cost of resistance than in the vaccination-dominated regime.

**Figure 6:**
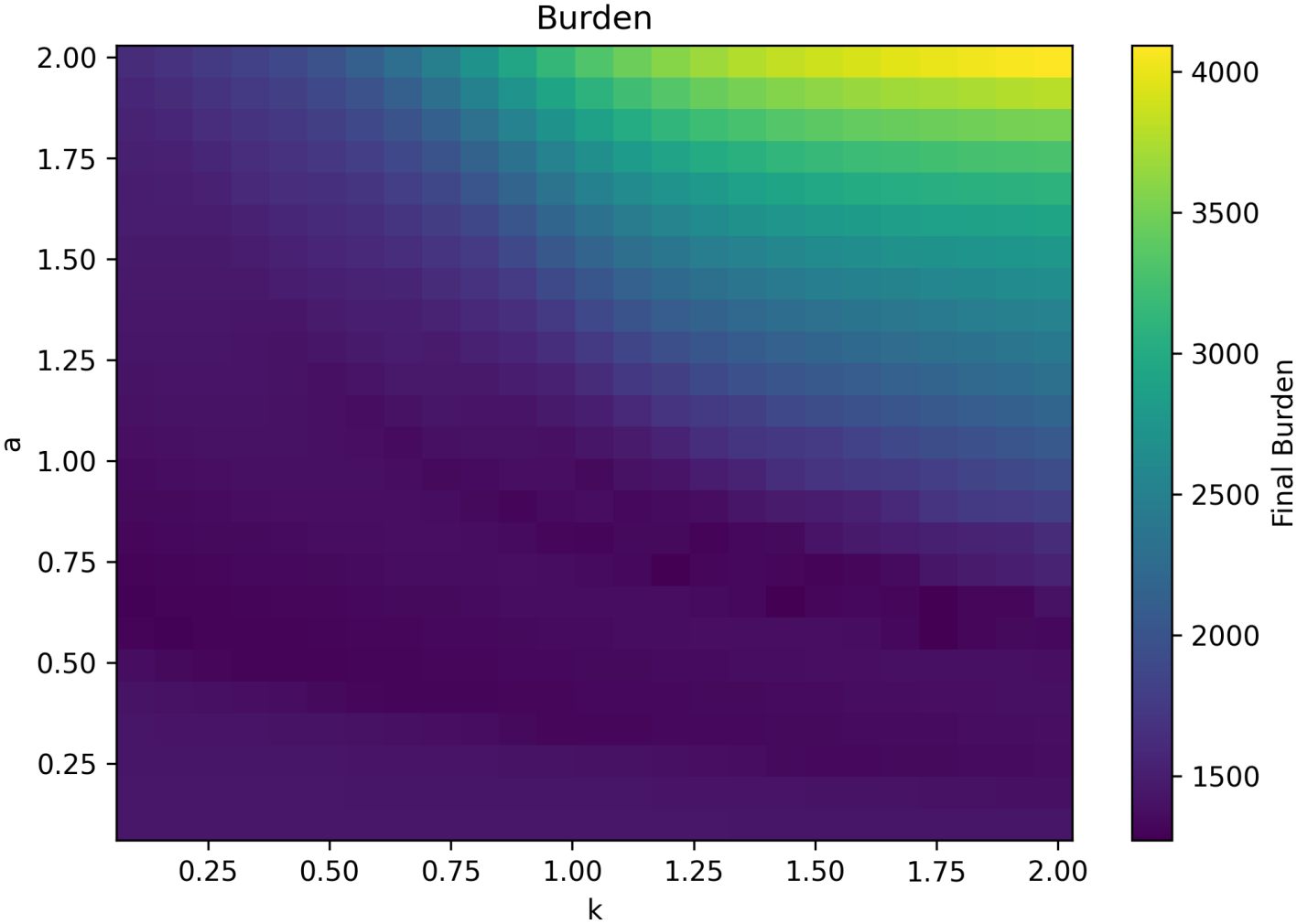
Cumulative population burden *B* (17) across the probability-weighting parameter *a* and the present-bias parameter *k*. The burden includes the costs of vaccination and antibiotic treatment, severe disease, death and antimicrobial resistance. Parameters are as in Figure 5.

### 4.4. Effect of relative intervention costs

The results above assume that antibiotics are more costly than vaccination (*c*_*A*_ − *c*_*V*_ = 0.3). To test whether the shift to antibiotic reliance depends on this assumption, we repeated the simulations for cost differences Δ*c* = *c*_*A*_ − *c*_*V*_ ∈ {−0.3, −0.2, −0.1, 0, 0.1, 0.2} (Figure 7); the case Δ*c* = 0.3 is the baseline shown in Figure 5D,E. In each case the mean cost was held at its baseline value, (*c*_*V*_ +*c*_*A*_)*/*2 = 1.45, by setting *c*_*V*_ = 1.45−Δ*c/*2 and *c*_*A*_ = 1.45+Δ*c/*2, so that only the relative cost of the two interventions changes. The corresponding equilibrium values of *I, T* and *V* are given in the SI, Section S7.

**Figure 7:**
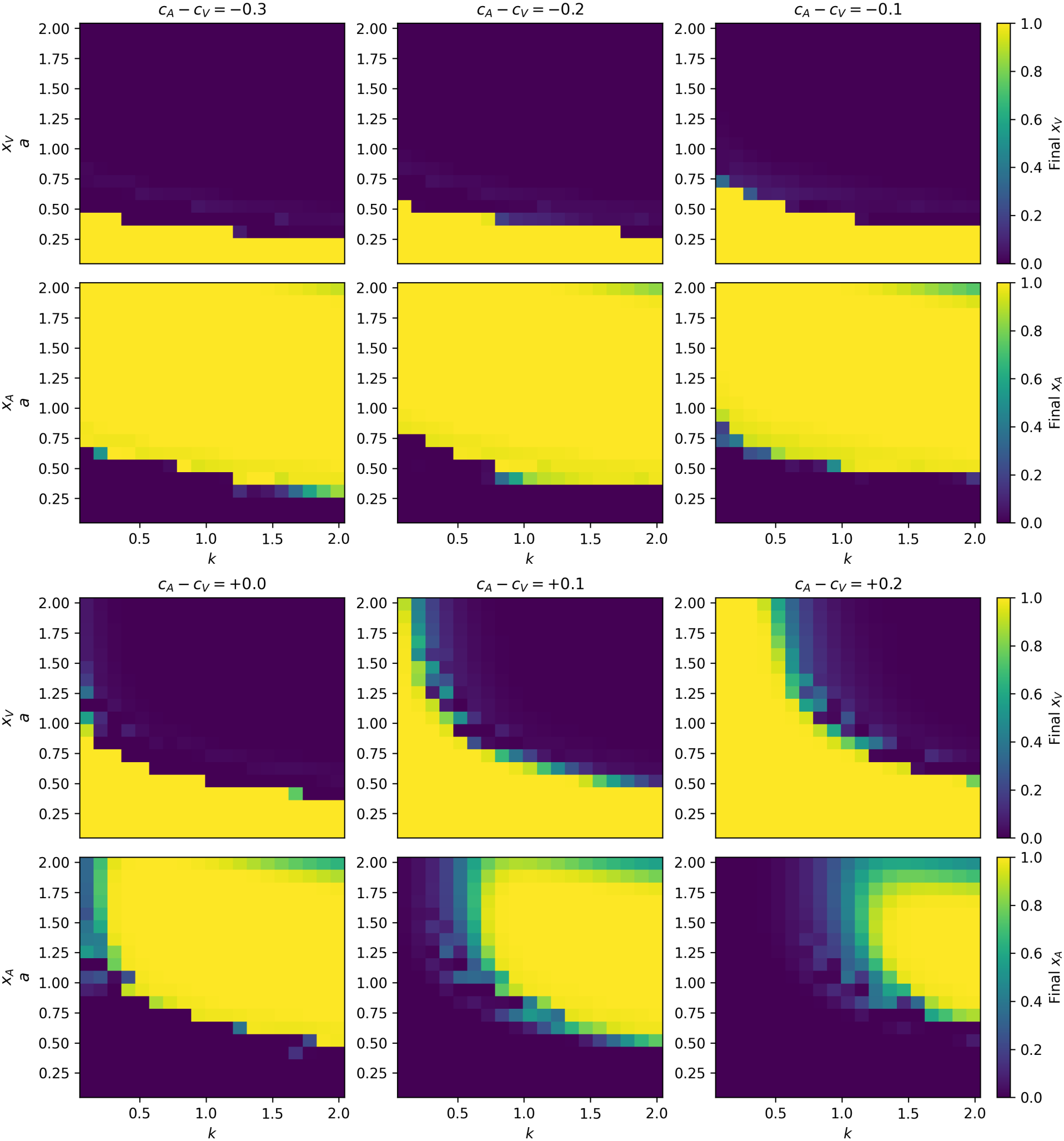
Equilibrium proportions of individuals inclined to vaccinate, *x*_*V*_ (first and third rows), and to rely on antibiotics, *x*_*A*_ (second and fourth rows), across the probability-weighting parameter *a* and the present-bias parameter *k*, for different cost differences between antibiotic treatment and vaccination, *c*_*A*_ − *c*_*V*_ . Upper two rows: *c*_*A*_ − *c*_*V*_ = −0.3, −0.2, −0.1; lower two rows: *c*_*A*_ − *c*_*V*_ = 0, 0.1, 0.2. The case *c*_*A*_ − *c*_*V*_ = 0.3 is shown in Figure 5D,E. Other parameters are given in Table 2.

When antibiotics are cheaper than vaccination (*c*_*A*_−*c*_*V*_ *<* 0), antibiotic reliance dominates almost the entire (*a, k*) plane, and vaccination persists only when probability weighting is weak, with little dependence on present bias (Figure 7, upper two rows). As antibiotics become relatively more costly, the vaccination-dominated region expands, first along the low-*a* edge and then towards low values of *k* and the antibiotic-dominated region shrinks towards high values of both *a* and *k* (Figure 7, lower two rows). However, the antibiotic-dominated region does not disappear within the range considered, including the baseline *c*_*A*_ − *c*_*V*_ = 0.3 (Figure 5 D,E). Making vaccination relatively cheaper therefore raises the level of bias needed for the population to shift to antibiotics, but does not prevent the shift once both biases are sufficiently strong. This suggests that correcting relative costs alone may not be sufficient to sustain vaccination, and that interventions addressing behavioral biases may also be needed.

## 5. Discussion

The control of bacterial infections depends not only on the availability of vaccines and antibiotics, but also on how individuals choose between them. In this study, we developed an SVITR epidemic model coupled with evolutionary game dynamics, in which individuals choose among vaccination, reliance on antibiotic treatment and no protection. Their choices are based on perceived payoffs that incorporate three behavioral dimensions: how likely the consequences of infection appear (certainty), how serious they are (severity), and how soon they occur (celerity). Our results show that when probability weighting and present bias are both strong, the population shifts from vaccination to antibiotic reliance, even when antibiotic treatment is more costly than vaccination (Figure 5). This shift substantially increases the burden of severe disease, mortality and resistance (Figure 6), and it is reduced, but not removed, by correcting the relative costs of the two interventions (Figure 7).

The shift towards antibiotic reliance arises from the different timing and certainty of the two interventions. Vaccination requires individuals to accept a certain cost immediately in exchange for protection against severe outcomes that are uncertain and may occur in the future. The cost of relying on antibiotics, in contrast, is incurred later and is therefore discounted more strongly. Present bias therefore penalises vaccination more than antibiotic treatment, because the cost of vaccination is experienced first. We show that as present bias increases, the level of infection required for vaccination to become attractive increases relative to that required for antibiotic treatment (25). At the same time, probability weighting reduces the perceived likelihood of severe disease and death, weakening the motivation to protect at all. Importantly, neither bias alone was sufficient to produce the shift in our simulations. When probability weighting was weak, the population continued to vaccinate even under strong present bias, and vice versa (Figure 5). It is the combination of underestimating severe outcomes and discounting their future occurrence that makes reactive treatment appear preferable to prevention.

Previous game-theoretic models have shown that individuals’ perceived risk of infection and of vaccination determines vaccine uptake, and that free-riding prevents voluntary vaccination from reaching the level needed for disease control Bauch and Earn (2004); Bauch (2005); Reluga et al. (2006). Our results extend these findings to a setting in which individuals choose between two protective strategies rather than only whether to vaccinate. Consistent with earlier models, we found that no protective strategy can be sustained once infection disappears, since protection is costly while offering no perceived benefit in the absence of disease. Our work adds present bias and the competition with antibiotic treatment, showing that these biases can change not only how many people protect themselves but which intervention they choose. Vaccination has been proposed as a key strategy for reducing antimicrobial resistance (Atkins et al., 2018), and antibiotic use has been described as a social dilemma in which individual benefits come at a shared cost (Colman et al., 2019).

Our results suggest that economic measures alone, such as reducing the cost of vaccination or increasing the cost of antibiotics, may not be sufficient to sustain vaccination when behavioral biases are strong (Figure 7). Interventions that address the biases directly may therefore be needed. To address certainty, risk communication could make the likelihood of severe disease more concrete, for example by sharing experiences of real cases rather than only statistics, since individuals who learn from experience tend to underweight rare events Hertwig et al. (2004). To address celerity, the immediate costs of vaccination could be reduced, for example by improving access, addressing concerns about side effects, and using reminders or default appointments Milkman et al. (2011); Chapman et al. (2010). At the same time, antibiotic stewardship, including restricting access to antibiotics without a prescription, would reduce the appeal of treatment as an easy alternative to prevention Morgan et al. (2011); Dyar et al. (2017). Because biased choices increase both disease burden and the cost of resistance, such behavioral interventions may contribute to the control of antimicrobial resistance as well as of the infection itself.

### 5.1. Limitations and future directions

Our model is based on several simplifying assumptions. First, antimicrobial resistance is represented only as a cost that increases with antibiotic use, rather than through the emergence and spread of resistant strains. Incorporating resistance dynamics would allow the feedback between antibiotic use, resistance and treatment effectiveness to be examined. Second, we assumed a homogeneous, well-mixed population in which all individuals share the same behavioral biases. In reality, risk perception and time preference vary with age, education and income, and decisions are shaped by social networks. Third, the behavioral parameters were not estimated from data. Surveys measuring risk perception and time preference in the context of vaccination and antibiotic use could be used to calibrate these parameters. Fourth, the model is not parameterised for a specific pathogen; applying it to infections such as pneumococcal disease, typhoid or pertussis, for which both vaccines and antibiotics are used, would strengthen its relevance. Despite these limitations, the model shows how biases in perceived risk and timing can shift a population from prevention to treatment, and why correcting relative costs alone may not reverse this shift.

### 5.2. Conclusion

behavioral biases in how individuals perceive risk and time can reverse the ranking of prevention and treatment that their objective costs would predict. Strategies for controlling bacterial infections and antimicrobial resistance should therefore consider not only the costs of interventions, but also how individuals perceive them.

## Declarations

### Data availability

No new data were generated or analysed in this study. All results were obtained by numerical simulation of the model described here, with parameter values given in Table 2. The code is available from the authors upon reasonable request.

### Author contributions

**Sujith S:** Formal analysis, Software, Writing – original draft.

**Gaurav Gupta:** Formal analysis, Methodology, Software, Investigation, Validation, Visualization, Writing – original draft, Writing – review & editing.

**Aniruddha Deka:** Formal analysis, Writing – original draft, Writing – review & editing.

**Samit Bhattacharyya:** Conceptualization, Methodology, Supervision, Project administration, Writing – review & editing. All authors read and approved the final manuscript.

