## Supplementary Information for "*Certainty-Severity-Celerity*: What Shapes Individuals’ Protective Behavior in Bacterial Epidemics?"

#### S1 Control reproduction number: next-generation matrix derivation

##### S1.1 Derivation via the next-generation matrix

At a disease-free state $(S^*, V^*, 0, 0, 0)$ with strategy frequencies $(x_V^*, x_A^*, x_N^*)$, the infected subsystem consists of the untreated and treated infected classes, $X = (I, T)^T$. Following the next-generation matrix method [1, 4], we write

$$\dot{X} = \mathcal{F}(X) - \mathcal{V}(X),$$

where $\mathcal{F}$ collects the terms that generate new infections and $\mathcal{V}$ collects all other transitions into and out of the infected classes.

From the $I$ and $T$ equations of the main text (Section 2.1),

$$\mathcal{F} = \begin{pmatrix} \beta\big[S + (1 - \varepsilon_V)V\big](I + T) \\ 0 \end{pmatrix}, \qquad \mathcal{V} = \begin{pmatrix} (\gamma + \sigma x_A)I \\ -\sigma x_A I + \gamma_T T \end{pmatrix}.$$

Writing

$$C = \beta\big[S^* + (1 - \varepsilon_V)V^*\big]$$

for the effective transmission rate at the disease-free state, the Jacobians of $\mathcal{F}$ and $\mathcal{V}$ with respect to $X$, evaluated at that state, are

$$D\mathcal{F} = \begin{pmatrix} C & C \\ 0 & 0 \end{pmatrix}, \qquad D\mathcal{V} = \begin{pmatrix} \gamma + \sigma x_A^* & 0 \\ -\sigma x_A^* & \gamma_T \end{pmatrix}.$$

Since $D\mathcal{V}$ is lower triangular with determinant $\gamma_T(\gamma + \sigma x_A^*) > 0$, it is invertible, with

$$(D\mathcal{V})^{-1} = \frac{1}{\gamma_T(\gamma + \sigma x_A^*)} \begin{pmatrix} \gamma_T & 0 \\ \sigma x_A^* & \gamma + \sigma x_A^* \end{pmatrix}.$$

The second row of $D\mathcal{F}$ is zero, and its first row is $(C,\, C)$, so the first row of the product is $C$ times the sum of the two rows of $(D\mathcal{V})^{-1}$:

$$D\mathcal{F}(D\mathcal{V})^{-1} = \frac{1}{\gamma_T(\gamma + \sigma x_A^*)} \begin{pmatrix} C(\gamma_T + \sigma x_A^*) & C(\gamma + \sigma x_A^*) \\ 0 & 0 \end{pmatrix} = \begin{pmatrix} \dfrac{C(\gamma_T + \sigma x_A^*)}{\gamma_T(\gamma + \sigma x_A^*)} & \dfrac{C}{\gamma_T} \\ 0 & 0 \end{pmatrix}.$$

Eigenvalues are given by,

$$\lambda_1 = \frac{C(\gamma_T + \sigma x_A^*)}{\gamma_T(\gamma + \sigma x_A^*)}, \qquad \lambda_2 = 0.$$

The control reproduction number is the spectral radius of the next-generation matrix, so at any disease-free state

$$\mathcal{R}_c = \rho\big(D\mathcal{F}(D\mathcal{V})^{-1}\big) = \frac{\beta\big[S^* + (1 - \varepsilon_V)V^*\big](\gamma_T + \sigma x_A^*)}{\gamma_T(\gamma + \sigma x_A^*)}, \tag{S1.1}$$

which is the control reproduction number of the main text (Section 3.1).

The two factors in (S1.1) have a direct interpretation. The first, $\beta\big[S^* + (1 - \varepsilon_V)V^*\big]$, is the effective transmission rate at the disease-free state, reduced by vaccination. The second,

$$\frac{\gamma_T + \sigma x_A^*}{\gamma_T(\gamma + \sigma x_A^*)} = \frac{1}{\gamma + \sigma x_A^*} + \frac{\sigma x_A^*}{\gamma + \sigma x_A^*} \cdot \frac{1}{\gamma_T},$$

is the mean infectious period: an infected individual spends on average $1/(\gamma + \sigma x_A^*)$ in the untreated class and, with probability $\sigma x_A^*/(\gamma + \sigma x_A^*)$, a further $1/\gamma_T$ under treatment. Since

$$\frac{1}{\gamma} - \frac{\gamma_T + \sigma x_A^*}{\gamma_T(\gamma + \sigma x_A^*)} = \frac{\sigma x_A^*(\gamma_T - \gamma)}{\gamma\,\gamma_T(\gamma + \sigma x_A^*)} \ \geq\ 0$$

whenever $\gamma_T \geq \gamma$, antibiotic treatment shortens the mean infectious period and so lowers $\mathcal{R}_c$.

#### S1.2 Evaluation at the disease-free equilibria

At a disease-free equilibrium $I^* = T^* = 0$. The $R$ equation then gives $\omega R^* = 0$, so $R^* = 0$, and the constraint $S + V + I + T + R = 1$ gives $S^* + V^* = 1$. The $V$ equation reduces to $\nu x_V^* S^* = 0$, so either $x_V^* = 0$ or $S^* = 0$. These two cases give the four families $DFE_1$–$DFE_4$, derived in Section S2.2. Since $\mathcal{R}_c$ depends on the equilibrium only through $S^*$, $V^*$ and $x_A^*$, we evaluate (S1.1) on each family.

**$DFE_1$ and $DFE_2$ ($x_V^* = 0$).** With $x_V^* = 0$ the vaccination flow $\nu x_V^* S^*$ vanishes for every $S^*$, so every split $(S^*, V^*) = (p, 1 - p)$, $p \in [0, 1]$, is a disease-free equilibrium. On $DFE_1 = (p, 1 - p, 0, 0, 0, 0, 0, 1)$ no one is inclined to use antibiotics, $x_A^* = 0$, and (S1.1) reduces to

$$\mathcal{R}_c(p) = \frac{\beta\big[p + (1 - \varepsilon_V)(1 - p)\big]}{\gamma}, \qquad p \in [0, 1], \tag{S1.2}$$

the expression used in Section 3.2 of the main text. Its endpoints are $\mathcal{R}_c(1) = \beta/\gamma$, when no one is vaccinated, and $\mathcal{R}_c(0) = \beta(1 - \varepsilon_V)/\gamma$, when the whole population is vaccinated. On $DFE_2 = (p, 1 - p, 0, 0, 0, 0, 1, 0)$, instead, $x_A^* = 1$, and

$$\mathcal{R}_c = \frac{\beta\big[p + (1 - \varepsilon_V)(1 - p)\big](\gamma_T + \sigma)}{\gamma_T(\gamma + \sigma)}, \qquad p \in [0, 1],$$

which is $\mathcal{R}_c(p)$ multiplied by $\gamma(\gamma_T + \sigma)/\big[\gamma_T(\gamma + \sigma)\big]$, a factor that is at most 1 because $\gamma_T \geq \gamma$.

**$DFE_3$ and $DFE_4$ ($S^* = 0$).** With $S^* = 0$ the vaccination flow vanishes for every $x_V^*$, and $S^* + V^* = 1$ gives $V^* = 1$. At the fully vaccinated state $DFE_3 = (0, 1, 0, 0, 0, 1, 0, 0)$, $x_A^* = 0$, and (S1.1) gives

$$\mathcal{R}_c^{(V)} = \frac{\beta(1 - \varepsilon_V)}{\gamma}, \tag{S1.3}$$

the same value as $\mathcal{R}_c(0)$ in (S1.2), since both states have $(S^*, V^*, x_A^*) = (0, 1, 0)$. The condition $\mathcal{R}_c^{(V)} < 1$, that is $\beta(1 - \varepsilon_V) < \gamma$, is the condition stated in Section 3.2 of the main text for full vaccination to prevent infection. On $DFE_4 = (0, 1, 0, 0, 0, p, 1 - p, 0)$, $p \in (0, 1)$, which exists only when $\delta(\tau_V)c_V = \delta(\tau_A)c_A$, the antibiotic inclination is $x_A^* = 1 - p$, and

$$\mathcal{R}_c = \frac{\beta(1 - \varepsilon_V)\big[\gamma_T + \sigma(1 - p)\big]}{\gamma_T\big[\gamma + \sigma(1 - p)\big]}.$$

In each case, infection cannot invade the disease-free state when $\mathcal{R}_c < 1$ and can invade when $\mathcal{R}_c > 1$. Whether the state is stable also depends on the behavioural eigenvalues, which are derived in Section S2.3.

### S2 Disease-free equilibria and their local stability

#### S2.1 Disease-free equilibria

At a disease-free state ($I = T = 0$), the strategy payoffs collapse to

$$f_V^{\text{ind}} = -\delta(\tau_V)c_V, \qquad f_A^{\text{ind}} = -\delta(\tau_A)c_A, \qquad f_N^{\text{ind}} = 0,$$

Solving the coupled equilibrium conditions for the epidemiological and behavioral layers together yields three families of disease-free equilibria and a single equilibrium point $(S, V, I, T, R, x_V, x_A, x_N)$:

$$DFE_1 = \{(p, 1-p, 0, 0, 0,\, 0, 0, 1) : p \in [0, 1]\}, \tag{S2.1}$$

$$DFE_2 = \{(p, 1-p, 0, 0, 0,\, 0, 1, 0) : p \in [0, 1]\}, \tag{S2.2}$$

$$DFE_3 = (0, 1, 0, 0, 0,\, 1, 0, 0), \tag{S2.3}$$

$$DFE_4 = \{(0, 1, 0, 0, 0,\, p, 1-p, 0) : p \in (0, 1)\}, \quad \text{only if } f_V^{\text{ind}} = f_A^{\text{ind}}. \tag{S2.4}$$

$DFE_1$ and $DFE_2$ are lines of equilibria parametrised by the susceptible/vaccinated split $p$: with $x_N = 1$ (resp. $x_A = 1$), the vaccination equation places no constraint on $p$, so any split of the population between $S$ and $V$ is admissible. $DFE_3$ is an isolated point at which the entire population is vaccinated and plays strategy $V$. $DFE_4$ exists only along the knife-edge condition $f_V^{\text{ind}} = f_A^{\text{ind}}$, i.e. $\delta(\tau_V)c_V = \delta(\tau_A)c_A$, at which vaccination and antibiotic reliance are exactly tied; $p$ here denotes the vaccinating fraction rather than the susceptible share.

**Remark.** The fully mixed disease-free state

$$E_{V,A,N} = \{(0, 1, 0, 0, 0,\, p, q, 1-p-q) : p, q \in (0, 1),\ p + q < 1\}$$

exists only if $f_V^{\text{ind}} = f_A^{\text{ind}} = f_N^{\text{ind}}$. Since $c_V > 0$ and $c_A > 0$, this three-way equality can never be satisfied, and $E_{V,A,N}$ is empty: any disease-free state with positive uptake of both protective strategies alongside $N$ is ruled out a priori.

#### S2.2 Derivation of the Disease-Free Equilibria

The coupled system has state $(S, V, I, T, R, x_V, x_A, x_N)$, subject to $S+V+I+T+R = 1$ and $x_V+x_A+x_N = 1$, so only six of the eight equations are independent. A disease-free equilibrium (DFE) is a fixed point of the full system with $I^* = T^* = 0$; we obtain all DFEs by setting the eight time derivatives (S2.5)–(S2.12) to zero with $I = T = 0$. Setting the derivatives of the five epidemiological compartments to zero,

$$\dot{S} = -\beta S(I + T) + \omega R - \nu x_V S = 0, \tag{S2.5}$$

$$\dot{V} = \nu x_V S - (1 - \varepsilon_V)\beta V(I + T) = 0, \tag{S2.6}$$

$$\dot{I} = \beta\big[S + (1 - \varepsilon_V)V\big](I + T) - (\gamma + \sigma x_A)I = 0, \tag{S2.7}$$

$$\dot{T} = \sigma x_A I - \gamma_T T = 0, \tag{S2.8}$$

$$\dot{R} = \gamma I + \gamma_T T - \omega R = 0, \tag{S2.9}$$

$$\dot{x}_V = x_V\big(f_V^{\text{ind}} - \bar{f}\big) = 0, \tag{S2.10}$$

$$\dot{x}_A = x_A\big(f_A^{\text{ind}} - \bar{f}\big) = 0, \tag{S2.11}$$

$$\dot{x}_N = x_N\big(f_N^{\text{ind}} - \bar{f}\big) = 0, \tag{S2.12}$$

where $\bar{f} = x_V f_V^{\text{ind}} + x_A f_A^{\text{ind}} + x_N f_N^{\text{ind}}$ is the population average payoff, and $f_V^{\text{ind}}, f_A^{\text{ind}}, f_N^{\text{ind}}$ are the perceived payoffs of the main text (Section 2.3).

With $I = T = 0$, (S2.9) gives $\omega R^* = 0$, so $R^* = 0$, and (S2.6) gives

$$x_V^* S^* = 0, \qquad \text{i.e.} \qquad x_V^* = 0 \ \text{ or } \ S^* = 0. \tag{S2.13}$$

Since all exposure terms vanish at $I = T = 0$, the payoffs reduce to the intervention costs,

$$f_V^{\text{ind}} = -d_V < 0, \qquad f_A^{\text{ind}} = -d_A < 0, \qquad f_N^{\text{ind}} = 0, \tag{S2.14}$$

where $d_V = \delta(\tau_V)c_V > 0$ and $d_A = \delta(\tau_A)c_A > 0$.

##### S2.2.1 Branch 1: $x_V^* = 0$

With $x_V^* = 0$ and $I = T = 0$, (S2.5) reduces to

$$-\beta S(0) + \omega R - \nu(0)S = \omega R = 0, \tag{S2.15}$$

which is satisfied automatically, since $R^* = 0$ by (S2.9), regardless of $S^*$. Thus $S^*$ is left unconstrained by the epidemiological equations. The normalization $S + V + I + T + R = 1$, with $I^* = T^* = R^* = 0$, then reduces to

$$S^* + V^* = 1. \tag{S2.16}$$

Hence $S^*$ may take any value in $[0, 1]$, with $V^* = 1 - S^*$: writing $S^* = p$,

$$(S^*, V^*) = (p,\, 1 - p), \qquad p \in [0, 1], \qquad x_V^* = 0. \tag{S2.17}$$

This is a one-parameter *line* of epidemiologically admissible states, not an isolated point.

With $x_V^* = 0$ fixed, the simplex constraint $x_V^* + x_A^* + x_N^* = 1$ leaves only $x_A^*$ and $x_N^* = 1 - x_A^*$ to be determined, from the two remaining replicator conditions (S2.11)–(S2.12). Since $x_A^*, x_N^* \geq 0$ and $x_A^* + x_N^* = 1$, there are three possibilities:

(i) $x_A^* = 1$ and $x_N^* = 0$;

(ii) $x_A^* = 0$ and $x_N^* = 1$;

(iii) $x_A^*$ and $x_N^*$ both strictly between 0 and 1.

**(i):** $x_A^* = 1$**,** $x_N^* = 0$ With $x_A^* = 1$, the prefactor $x_N^* = 0$ annihilates (S2.12) identically, and the bracket in (S2.11) is multiplied by $x_A^* = 1 \neq 0$; but $\bar{f} = f_A^{\text{ind}}$ when $x_A^* = 1$, so $f_A^{\text{ind}} - \bar{f} = 0$ automatically. Hence (S2.11) and (S2.12) are satisfied identically, for any admissible parameter values: the pure state $x_A^* = 1$ is always a replicator fixed point. Combined with the epidemiological line $(S^*, V^*) = (p, 1 - p)$, $p \in [0, 1]$, from (S2.17), this gives the one-parameter line of equilibria

$$DFE_2 = \big\{(p,\, 1 - p,\, 0, 0, 0,\, 0, 1, 0) : p \in [0, 1]\big\}. \tag{S2.18}$$

**(ii):** $x_A^* = 0$**,** $x_N^* = 1$ By the identical argument with $A$ and $N$ exchanged, the pure state $x_N^* = 1$ is always a replicator fixed point, and combined with the epidemiological line from (S2.17) gives the second one-parameter line of equilibria

$$DFE_1 = \big\{(p,\, 1 - p,\, 0, 0, 0,\, 0, 0, 1) : p \in [0, 1]\big\}. \tag{S2.19}$$

**(iii):** $x_A^*, x_N^* \in (0, 1)$ With $x_V^* = 0$ and both $x_A^*, x_N^* > 0$, the prefactors in (S2.11) and (S2.12) are nonzero, so $\dot{x}_A^* = \dot{x}_N^* = 0$ requires the bracketed factors themselves to vanish:

$$f_A^{\text{ind}} - \bar{f} = 0, \qquad\qquad f_N^{\text{ind}} - \bar{f} = 0. \tag{S2.20}$$

Both equations equate the respective payoff to the same population average $\bar{f}$, so

$$f_A^{\text{ind}} = \bar{f} = f_N^{\text{ind}} \qquad \Longrightarrow \qquad f_A^{\text{ind}} = f_N^{\text{ind}}. \tag{S2.21}$$

Thus a mixed equilibrium with both $x_A^*, x_N^*$ strictly between 0 and 1 would require $f_A^{\text{ind}} = f_N^{\text{ind}}$. But by (S2.14), $f_N^{\text{ind}} = 0$ while $f_A^{\text{ind}} = -d_A < 0$, so this equality can never hold, and case (iii) is empty for any admissible parameter values.

###### S2.2.2 Branch 2: $S^* = 0$

Here $x_V^*$ is *not* assumed to vanish: note from (S2.13) that $x_V^* S^* = 0$ is satisfied by $S^* = 0$ alone, for *any* value of $x_V^*$. With $S^* = 0$ and $I = T = 0$, (S2.5) reduces to

$$-\beta(0)(0) + \omega R - \nu x_V(0) = \omega R = 0, \tag{S2.22}$$

which is again satisfied automatically by $R^* = 0$, for any $x_V^*$: the susceptible equation places no further restriction on $x_V^*$ in this branch. The normalization $S + V + I + T + R = 1$, with $S^* = I^* = T^* = R^* = 0$, then forces

$$V^* = 1. \tag{S2.23}$$

Unlike Branch 1, the epidemiological state here is a single *point*,

$$(S^*, V^*) = (0, 1), \tag{S2.24}$$

not a line, since $S^* = 0$ is fixed rather than free. The admissible value(s) of $x_V^*$, $x_A^*$ and $x_N^*$ are determined separately by the replicator equilibrium conditions (S2.10)–(S2.12), to which we now turn. Since $x_V^* = 0$ simply returns the $p = 0$ endpoint of the lines already found in cases (i)–(ii) of Section S2.2.1, the cases of interest here are those with $x_V^* > 0$; together with $x_V^* + x_A^* + x_N^* = 1$, these split into four sub-branches:

(i) $x_V^* = 1$, $x_A^* = x_N^* = 0$;

(ii) $x_V^*, x_N^* \in (0, 1)$, $x_A^* = 0$;

(iii) $x_V^*, x_A^* \in (0, 1)$, $x_N^* = 0$;

(iv) $x_V^*, x_A^*, x_N^*$ all strictly between 0 and 1.

**(i):** $x_V^* = 1$**,** $x_A^* = x_N^* = 0$ With $x_V^* = 1$, the prefactors $x_A^* = 0$ and $x_N^* = 0$ annihilate (S2.11) and (S2.12) identically, and $\bar{f} = f_V^{\text{ind}}$ when $x_V^* = 1$, so $f_V^{\text{ind}} - \bar{f} = 0$ automatically in (S2.10). Hence, as with every pure strategy, $x_V^* = 1$ is a replicator fixed point for any admissible parameter values, with no further condition required. Combined with the epidemiological point $(S^*, V^*) = (0, 1)$ from (S2.24), this gives the isolated equilibrium

$$DFE_3 = (0,\, 1,\, 0, 0, 0,\, 1, 0, 0). \tag{S2.25}$$

Unlike $DFE_1$ and $DFE_2$, this is a single point rather than a line, since the underlying epidemiological state $(S^*, V^*) = (0, 1)$ is itself fixed in Branch 2.

**(ii):** $x_V^*, x_N^* \in (0, 1)$**,** $x_A^* = 0$ With $x_A^* = 0$ and both $x_V^*, x_N^* > 0$, the prefactors in (S2.10) and (S2.12) are nonzero, so $\dot{x}_V^* = \dot{x}_N^* = 0$ requires

$$f_V^{\text{ind}} - \bar{f} = 0, \qquad\qquad f_N^{\text{ind}} - \bar{f} = 0, \tag{S2.26}$$

and hence, as in case (iii) of Section S2.2.1,

$$f_V^{\text{ind}} = f_N^{\text{ind}}. \tag{S2.27}$$

But by (S2.14), $f_N^{\text{ind}} = 0$ while $f_V^{\text{ind}} = -d_V < 0$, so (S2.27) can never hold. Hence **no such equilibrium exists**: sub-branch (ii) is empty for any admissible parameter values.

**(iii):** $x_V^*, x_A^* \in (0, 1)$**,** $x_N^* = 0$ With $x_N^* = 0$ and both $x_V^*, x_A^* > 0$, the same argument applied to (S2.10) and (S2.11) gives

$$f_V^{\text{ind}} = f_A^{\text{ind}}. \tag{S2.28}$$

A mixed $V$-$A$ equilibrium therefore exists only along the knife-edge condition $f_V^{\text{ind}} = f_A^{\text{ind}}$; away from it, no such equilibrium exists. Using $f_V^{\text{ind}} = -\delta(\tau_V)c_V$ and $f_A^{\text{ind}} = -\delta(\tau_A)c_A$ from (S2.14), the condition reads $\delta(\tau_V)c_V = \delta(\tau_A)c_A$, and combined with the epidemiological point $(S^*, V^*) = (0, 1)$ from (S2.24), this is exactly the family $DFE_4$ of the main text (Section 3.2):

$$DFE_4 = \big\{(0,\, 1,\, 0, 0, 0,\, p,\, 1 - p,\, 0) : p \in (0, 1)\big\}, \qquad \text{only if } \delta(\tau_V)c_V = \delta(\tau_A)c_A. \tag{S2.29}$$

**(iv):** $x_V^*, x_A^*, x_N^* \in (0,1)$ With all three prefactors nonzero, $\dot{x}_V^* = \dot{x}_A^* = \dot{x}_N^* = 0$ requires all three brackets in (S2.10)–(S2.12) to vanish simultaneously, giving

$$f_V^{\text{ind}} = \bar{f} = f_A^{\text{ind}} = \bar{f} = f_N^{\text{ind}} \qquad \Longrightarrow \qquad f_V^{\text{ind}} = f_A^{\text{ind}} = f_N^{\text{ind}}. \tag{S2.30}$$

In particular, this requires $f_V^{\text{ind}} = f_N^{\text{ind}}$, which by (S2.14) is the same equality already shown impossible in case (ii) of Section S2.2.2, since $f_N^{\text{ind}} = 0$ while $f_V^{\text{ind}} = -d_V < 0$. Hence (S2.30) can never hold: **no fully mixed disease-free equilibrium exists**, for any admissible parameter values.

#### S2.3 Local stability of disease-free equilibria

We assess the local stability of the disease-free equilibria by linearizing the fully coupled epidemiological–behavioral system around each equilibrium. Throughout, $x_i$ denotes the fraction of the population *inclined towards adopting* strategy $i$, rather than the fraction currently carrying out that intervention.

##### S2.3.1 General structure

All three strategy payoffs are affine in the total infectious fraction $I + T$. Writing

$$\Lambda = L_S + w(\pi_D)\delta(\tau_D)L_D,$$

the perceived payoffs may be expressed as

$$f_V^{\text{ind}} = -d_V - K_V(I+T), \qquad f_A^{\text{ind}} = -d_A - K_A(I+T), \qquad f_N^{\text{ind}} = -K_N(I+T), \tag{S2.31}$$

where

$$\begin{aligned} d_V &= \delta(\tau_V)c_V, & d_A &= \delta(\tau_A)c_A, \\ K_V &= (1-\varepsilon_V)\delta(\tau_S)w(\pi_S^V)\Lambda, & K_A &= \delta(\tau_S)w(\pi_S^A)\Lambda, & K_N &= \delta(\tau_S)w(\pi_S)\Lambda, \end{aligned} \tag{S2.32}$$

all of which are strictly positive. Write $\bar{K} = x_V K_V + x_A K_A + x_N K_N$ for the population average of the sensitivity constants, in analogy with $\bar{f} = x_V f_V^{\text{ind}} + x_A f_A^{\text{ind}} + x_N f_N^{\text{ind}}$.

**The epidemiological rows** The five epidemiological equations of the main text (Section 2.1) are explicit polynomials in $(S, V, I, T, R)$, so their partial derivatives are read off directly. For example, from $\dot{S} = -\beta S(I+T) + \omega R - \nu x_V S$,

$$\frac{\partial \dot{S}}{\partial S} = -\beta(I+T) - \nu x_V, \quad \frac{\partial \dot{S}}{\partial V} = 0, \quad \frac{\partial \dot{S}}{\partial I} = \frac{\partial \dot{S}}{\partial T} = -\beta S, \quad \frac{\partial \dot{S}}{\partial R} = \omega, \quad \frac{\partial \dot{S}}{\partial x_V} = -\nu S, \quad \frac{\partial \dot{S}}{\partial x_A} = \frac{\partial \dot{S}}{\partial x_N} = 0,$$

which is exactly the first row of $J$ below. The remaining epidemiological rows $(V, I, T, R)$ follow by the same direct differentiation of the corresponding equations; none of them depend on $x_A, x_N$, and only the $I$-row depends on $x_A$ (through the treatment term $\sigma x_A I$).

**The replicator rows** These three rows take more work, because $\bar{f} = \sum_j x_j f_j^{\text{ind}}$ depends on every $x_j$. Write $\dot{x}_i = x_i f_i^{\text{ind}} - x_i \bar{f}$ for $i \in \{V, A, N\}$. Since $f_j^{\text{ind}}$ depends only on $(I, T)$, not on any $x_k$, the product rule gives, for $i, k \in \{V, A, N\}$,

$$\frac{\partial \dot{x}_i}{\partial x_k} = \delta_{ik} f_i^{\text{ind}} + x_i \frac{\partial f_i^{\text{ind}}}{\partial x_k} - \delta_{ik}\bar{f} - x_i \frac{\partial \bar{f}}{\partial x_k} = \delta_{ik}\bigl(f_i^{\text{ind}} - \bar{f}\bigr) - x_i f_k^{\text{ind}},$$

using $\partial \bar{f}/\partial x_k = f_k^{\text{ind}} + \sum_j x_j \, \partial f_j^{\text{ind}}/\partial x_k = f_k^{\text{ind}}$, and where $\delta_{ik}$ is the Kronecker delta (1 if $i = k$, 0 otherwise). This one formula gives all nine entries of the replicator block: each diagonal entry ($k = i$) is $(f_i^{\text{ind}} - \bar{f}) - x_i f_i^{\text{ind}}$, and each off-diagonal entry ($k \neq i$) is $-x_i f_k^{\text{ind}}$ — exactly as shown in rows six through eight of $J$ below. For the coupling to $(I, T)$: since $\partial f_j^{\text{ind}}/\partial I = \partial f_j^{\text{ind}}/\partial T = -K_j$ from the affine form above,

$$\frac{\partial \dot{x}_i}{\partial I} = \frac{\partial \dot{x}_i}{\partial T} = x_i \left( -K_i - \sum_j x_j(-K_j) \right) = x_i(\bar{K} - K_i),$$

so the $I$- and $T$-column entries are identical in every replicator row, both equal to $x_i(\bar{K} - K_i)$.

With this notation the Jacobian of the coupled system, in the ordering $(S, V, I, T, R, x_V, x_A, x_N)$, is

$$
J = \begin{bmatrix}
-\beta(I+T) - \nu x_V & 0 & -\beta S & -\beta S & \omega & -\nu S & 0 & 0 \\
\nu x_V & -(1-\varepsilon_V)\beta(I+T) & -(1-\varepsilon_V)\beta V & -(1-\varepsilon_V)\beta V & 0 & \nu S & 0 & 0 \\
\beta(I+T) & (1-\varepsilon_V)\beta(I+T) & \beta\big[S + (1-\varepsilon_V)V\big] - \gamma - \sigma x_A & \beta\big[S + (1-\varepsilon_V)V\big] & 0 & 0 & -\sigma I & 0 \\
0 & 0 & \sigma x_A & -\gamma_T & 0 & 0 & \sigma I & 0 \\
0 & 0 & \gamma & \gamma_T & -\omega & 0 & 0 & 0 \\
0 & 0 & x_V(\bar{K} - K_V) & x_V(\bar{K} - K_V) & 0 & (f_V^{\text{ind}} - \bar{f}) - x_V f_V^{\text{ind}} & -x_V f_A^{\text{ind}} & -x_V f_N^{\text{ind}} \\
0 & 0 & x_A(\bar{K} - K_A) & x_A(\bar{K} - K_A) & 0 & -x_A f_V^{\text{ind}} & (f_A^{\text{ind}} - \bar{f}) - x_A f_A^{\text{ind}} & -x_A f_N^{\text{ind}} \\
0 & 0 & x_N(\bar{K} - K_N) & x_N(\bar{K} - K_N) & 0 & -x_N f_V^{\text{ind}} & -x_N f_A^{\text{ind}} & (f_N^{\text{ind}} - \bar{f}) - x_N f_N^{\text{ind}}
\end{bmatrix}
$$

Two structural features make every calculation below simpler.

First, at any disease-free equilibrium the $I$- and $T$-rows have nonzero entries only in the $I, T$ columns. So $(I, T)$ always forms an independent $2 \times 2$ block,

$$
J_{IT} = \begin{bmatrix} \Phi - \gamma - \sigma x_A^* & \Phi \\ \sigma x_A^* & -\gamma_T \end{bmatrix}, \qquad \Phi := \beta\big[S^* + (1-\varepsilon_V)V^*\big]. \tag{S2.33}
$$

Its determinant is $\det J_{IT} = \gamma_T(\gamma + \sigma x_A^*)\big(1 - \mathcal{R}_c\big)$, where $\mathcal{R}_c = \Phi(\gamma_T + \sigma x_A^*)\big/\big[\gamma_T(\gamma + \sigma x_A^*)\big]$ is the same control reproduction number defined in the main text (Section 3.1). By the Routh–Hurwitz criterion for a $2 \times 2$ system [2, 3], this block is stable exactly when $\det J_{IT} > 0$ and $\operatorname{tr} J_{IT} < 0$. The first condition holds exactly when $\mathcal{R}_c < 1$, and the second then follows automatically. When $x_A^* = 0$ the block is triangular, with eigenvalues $\Phi - \gamma$ and $-\gamma_T$. Otherwise its two eigenvalues, written $\lambda_{1,2}(J_{IT})$, are the roots of $\lambda^2 - (\operatorname{tr} J_{IT})\lambda + \det J_{IT} = 0$.

Second, $x_N$ is kept as a separate state variable purely for symmetry, even though the constraint $x_V + x_A + x_N = 1$ makes it redundant. This redundancy produces one extra eigenvalue, always equal to $-\bar{f}$; it does not correspond to a real perturbation and is discarded throughout. Stability is therefore assessed on the invariant set $\{(S, V, I, T, R) \mid S + V + I + T + R = 1\} \cap \{(x_V, x_A, x_N) \mid x_V + x_A + x_N = 1\}$. $DFE_1$, $DFE_2$ and $DFE_4$ are lines of equilibria, so each also has a neutral direction along its own line; stability for these is understood transverse to that line.

##### S2.3.2 Stability of $DFE_1$

At $DFE_1 = (p,\, 1-p,\, 0, 0, 0,\, 0, 0, 1)$ the entire population forgoes protection, so $\bar{f} = 0$ and $\bar{K} = K_N$, whence $\bar{K} - K_N = 0$. Every off–diagonal entry of the rows $x_V$ and $x_A$ carries a factor $x_V$ or $x_A$ and therefore vanishes. Writing $\Phi_1 = \beta\big[p + (1-\varepsilon_V)(1-p)\big]$,

$$
J(DFE_1) = \begin{bmatrix}
0 & 0 & -\beta p & -\beta p & \omega & -\nu p & 0 & 0 \\
0 & 0 & -(1-\varepsilon_V)\beta(1-p) & -(1-\varepsilon_V)\beta(1-p) & 0 & \nu p & 0 & 0 \\
0 & 0 & \Phi_1 - \gamma & \Phi_1 & 0 & 0 & 0 & 0 \\
0 & 0 & 0 & -\gamma_T & 0 & 0 & 0 & 0 \\
0 & 0 & \gamma & \gamma_T & -\omega & 0 & 0 & 0 \\
0 & 0 & 0 & 0 & 0 & -d_V & 0 & 0 \\
0 & 0 & 0 & 0 & 0 & 0 & -d_A & 0 \\
0 & 0 & 0 & 0 & 0 & d_V & d_A & 0
\end{bmatrix}
$$

The $S$- and $V$-columns vanish identically, and the diagonal entry of the $x_N$-row is also zero; together these give three zero eigenvalues. The rest of the matrix is triangular, so the characteristic polynomial factorises completely,

$$
\det\big(J - \lambda \mathbb{I}\big) = -\lambda^3(\lambda + d_V)(\lambda + d_A)(\lambda + \gamma_T)(\lambda + \omega)\big(\Phi_1 - \gamma - \lambda\big),
$$

$$
\lambda = 0\ (\times 3), \quad -d_V, \quad -d_A, \quad -\gamma_T, \quad -\omega, \quad \Phi_1 - \gamma. \tag{S2.34}
$$

The three zero eigenvalues are structural, not accidental: one comes from $S + V + I + T + R = 1$, one from $x_V + x_A + x_N = 1$ (here $-\bar{f} = 0$), and one from moving along the line of equilibria. Of the remaining eigenvalues, $-\gamma_T$ and $-\omega$ are always negative, and so are $-d_V$ and $-d_A$ — these last two simply say that with no infection present, doing nothing is the strictly best choice, $f_N^{\text{ind}} = 0 > f_V^{\text{ind}}, f_A^{\text{ind}}$. So $DFE_1$ is always stable in the behavioral directions, and stability comes down to the single eigenvalue $\Phi_1 - \gamma$. Since $x_A = 0$ makes the treatment factor $(\gamma_T + \sigma x_A)/\gamma_T$ equal to 1, the condition $\Phi_1 < \gamma$ is precisely

$$\mathcal{R}_c = \frac{\beta\big[S + (1-\varepsilon_V)V\big]}{\gamma} < 1 \qquad \Longleftrightarrow \qquad p < p^* = \frac{\gamma - \beta(1-\varepsilon_V)}{\beta\,\varepsilon_V}. \tag{S2.35}$$

Stability therefore varies along the line of equilibria: the whole line is stable when $\beta < \gamma$, none of it is stable when $\beta(1-\varepsilon_V) \geq \gamma$, and otherwise precisely the segment $p < p^*$ is stable. The two endpoints recover the reproduction numbers of Section S1.2, $\mathcal{R}_c = \beta/\gamma$ at $p = 1$ and $\mathcal{R}_c = \beta(1-\varepsilon_V)/\gamma$ at $p = 0$.

##### S2.3.3 Stability of $DFE_2$

At $DFE_2 = (p,\, 1-p,\, 0,0,0,\, 0,1,0)$ the whole population relies on antibiotics, so $\bar{f} = -d_A$ and $\bar{K} = K_A$, giving $\bar{K} - K_A = 0$. The $x_V$- and $x_N$-rows collapse because $x_V = x_N = 0$. With $\Phi_1$ as above,

$$J(DFE_2) = \begin{bmatrix}
0 & 0 & -\beta p & -\beta p & \omega & -\nu p & 0 & 0 \\
0 & 0 & -(1-\varepsilon_V)\beta(1-p) & -(1-\varepsilon_V)\beta(1-p) & 0 & \nu p & 0 & 0 \\
0 & 0 & \Phi_1 - \gamma - \sigma & \Phi_1 & 0 & 0 & 0 & 0 \\
0 & 0 & \sigma & -\gamma_T & 0 & 0 & 0 & 0 \\
0 & 0 & \gamma & \gamma_T & -\omega & 0 & 0 & 0 \\
0 & 0 & 0 & 0 & 0 & d_A - d_V & 0 & 0 \\
0 & 0 & 0 & 0 & 0 & d_V & d_A & 0 \\
0 & 0 & 0 & 0 & 0 & 0 & 0 & d_A
\end{bmatrix}$$

As at $DFE_1$, the $S$- and $V$-columns are again identically zero (since $x_V = 0$ here too), so $\det\big(J(DFE_2) - \lambda\mathbb{I}\big)$ carries an overall factor $\lambda^2$. Deleting those two rows and columns leaves a block-triangular $6 \times 6$ matrix in $(I, T, R, x_V, x_A, x_N)$:

- $(I, T)$ forms the independent block $J_{IT}$, evaluated at $x_A = 1$. The entries connecting $\{I, T\}$ to $\{x_V, x_A, x_N\}$ are all zero at this equilibrium: $x_V(\bar{K} - K_V) = 0$ and $x_N(\bar{K} - K_N) = 0$ because $x_V = x_N = 0$, while $x_A(\bar{K} - K_A) = 1 \cdot (\bar{K} - K_A) = 0$ because $\bar{K} = K_A$.

- The $R$-row depends on $I, T$, but nothing depends on $R$.

- The replicator block in $(x_V, x_A, x_N)$ is lower triangular, with diagonal $(d_A - d_V,\, d_A,\, d_A)$.

Hence

$$\det\big(J(DFE_2) - \lambda\mathbb{I}\big) = \lambda^2(-\omega - \lambda)\det\big(J_{IT} - \lambda\mathbb{I}\big)\,(d_A - d_V - \lambda)(d_A - \lambda)^2,$$

so that

$$\lambda = 0\ (\times 2), \quad -\omega, \quad d_A - d_V, \quad d_A\ (\times 2), \quad \lambda_{1,2}\big(J_{IT}\big), \tag{S2.36}$$

where $J_{IT}$ is evaluated at $x_A = 1$. One copy of $d_A$ is the mode transverse to the simplex (eigenvalue $-\bar{f} = d_A$) and is discarded; the other copy is a genuine direction. Since $d_A = \delta(\tau_A)c_A > 0$ for any positive antibiotic cost, this remaining eigenvalue is strictly positive, so $DFE_2$ is unstable for all parameter values, regardless of $\mathcal{R}_c$. The instability is purely behavioral: with no infection circulating, the antibiotic strategy pays its cost for no benefit, so $f_N^{\mathrm{ind}} = 0 > f_A^{\mathrm{ind}}$, and the non-protecting strategy grows at rate $d_A$. The remaining eigenvalue $d_A - d_V$ just compares the two protective strategies against each other, and only decides whether $V$ also grows near this state.

##### S2.3.4 Stability of $DFE_3$

At $DFE_3 = (0,\, 1,\, 0,0,0,\, 1,0,0)$ every individual plays $V$, so $\bar{f} = -d_V$ and $\bar{K} = K_V$, giving $\bar{K} - K_V = 0$. The $x_A$- and $x_N$-rows collapse. Here $\Phi = \beta(1-\varepsilon_V)$, and unlike the previous two cases, this equilibrium is an isolated point rather than a line. Since $S = 0$, the $V$-column vanishes; and since $x_V = 1$, the entry $-\nu x_V = -\nu$ appears:

$$J(DFE_3) = \begin{bmatrix}
-\nu & 0 & 0 & 0 & \omega & 0 & 0 & 0 \\
\nu & 0 & -(1-\varepsilon_V)\beta & -(1-\varepsilon_V)\beta & 0 & 0 & 0 & 0 \\
0 & 0 & \beta(1-\varepsilon_V) - \gamma & \beta(1-\varepsilon_V) & 0 & 0 & 0 & 0 \\
0 & 0 & 0 & -\gamma_T & 0 & 0 & 0 & 0 \\
0 & 0 & \gamma & \gamma_T & -\omega & 0 & 0 & 0 \\
0 & 0 & 0 & 0 & 0 & d_V & d_A & 0 \\
0 & 0 & 0 & 0 & 0 & 0 & d_V - d_A & 0 \\
0 & 0 & 0 & 0 & 0 & 0 & 0 & d_V
\end{bmatrix}$$

Unlike $DFE_1$ and $DFE_2$, it is the $V$-column (not the $S$-column) that vanishes identically here, because every $V$-dependent term in the model carries a factor of $(I+T)$, which is zero at any DFE regardless of $x_V$. Expanding $\det\big(J(DFE_3)-\lambda\mathbb{I}\big)$ along that (entirely zero) $V$-column gives a factor $(0-\lambda)=-\lambda$, times the $7\times 7$ minor left after deleting the $V$-row and $V$-column. Within that minor:

- the $S$-column is nonzero only in the $S$-row itself, giving a further factor $-\nu-\lambda$;
- $x_A=0$ makes the block $J_{IT}$ triangular, with eigenvalues $\beta(1-\varepsilon_V)-\gamma$ and $-\gamma_T$;
- the $R$-row depends on $I,T$, but nothing depends on $R$ (factor $-\omega-\lambda$);
- the replicator block in $(x_V,x_A,x_N)$ is upper triangular, with diagonal $(d_V,\,d_V-d_A,\,d_V)$.

Hence

$$\det\big(J(DFE_3)-\lambda\mathbb{I}\big)=(-\lambda)(-\nu-\lambda)\big(\beta(1-\varepsilon_V)-\gamma-\lambda\big)(-\gamma_T-\lambda)(-\omega-\lambda)\,(d_V-\lambda)(d_V-d_A-\lambda)(d_V-\lambda),$$

so the characteristic polynomial again factorises completely and

$$\lambda=0,\quad -\nu,\quad -\omega,\quad -\gamma_T,\quad \beta(1-\varepsilon_V)-\gamma,\quad d_V-d_A,\quad d_V\ (\times 2). \tag{S2.37}$$

Only one zero eigenvalue occurs, from $S+V+I+T+R=1$; there is no additional neutral direction here, because $DFE_3$ is a single point, not a line. One copy of $d_V$ is the transverse-to-simplex mode and is discarded. Since $d_V=\delta(\tau_V)c_V>0$, the remaining copy is strictly positive, so $DFE_3$ is unstable for all parameter values. As before, the instability is behavioral: vaccinating costs something but gives no benefit when no infection is present, $f_N^{\text{ind}}=0>f_V^{\text{ind}}$. Note that $\beta(1-\varepsilon_V)-\gamma=\gamma\big(\mathcal{R}_c^{(V)}-1\big)$, with $\mathcal{R}_c^{(V)}=\beta(1-\varepsilon_V)/\gamma$ the reproduction number of the fully vaccinated disease-free state (matching Section 3.2 of the main text). So even when this is below 1 — i.e. even when the epidemiological directions are stable — the positive behavioral eigenvalue $d_V$ still keeps $DFE_3$ unstable.

##### S2.3.5 Stability of $DFE_4$

Recall that $DFE_4=(0,\,1,\,0,0,0,\,p,\,1-p,\,0)$, with $p\in(0,1)$, exists only when $f_V^{\text{ind}}=f_A^{\text{ind}}$, i.e. $\delta(\tau_V)c_V=\delta(\tau_A)c_A=:a$. Here $p$ is the vaccinating fraction of the population, not the susceptible share as in $DFE_1$ and $DFE_2$. In this case $\bar{f}=-a$ and $\bar{K}=pK_V+(1-p)K_A$, so

$$\bar{K}-K_V=(1-p)(K_A-K_V),\qquad \bar{K}-K_A=p(K_V-K_A),$$

and neither of these vanishes in general. $DFE_4$ is the only equilibrium where the replicator rows keep nonzero entries in the $I$- and $T$-columns, coupling the behavioral and epidemiological variables. Writing $\Phi=\beta(1-\varepsilon_V)$ and $\kappa=p(1-p)(K_V-K_A)$,

$$J(DFE_4)=\begin{bmatrix}
-\nu p & 0 & 0 & 0 & \omega & 0 & 0 & 0\\
\nu p & 0 & -(1-\varepsilon_V)\beta & -(1-\varepsilon_V)\beta & 0 & 0 & 0 & 0\\
0 & 0 & \Phi-\gamma-\sigma(1-p) & \Phi & 0 & 0 & 0 & 0\\
0 & 0 & \sigma(1-p) & -\gamma_T & 0 & 0 & 0 & 0\\
0 & 0 & \gamma & \gamma_T & -\omega & 0 & 0 & 0\\
0 & 0 & -\kappa & -\kappa & 0 & ap & ap & 0\\
0 & 0 & \kappa & \kappa & 0 & a(1-p) & a(1-p) & 0\\
0 & 0 & 0 & 0 & 0 & 0 & 0 & a
\end{bmatrix}$$

As in $DFE_3$, the $V$-column vanishes identically (again because every $V$-dependent term carries a factor $I+T=0$), giving a factor $-\lambda$. Deleting the $V$-row and $V$-column leaves the $S$-column nonzero only in the $S$-row, giving a further factor $-\nu p-\lambda$.

The coupling term $\kappa$ does not affect the spectrum: the *rows* of $I$ and $T$ still vanish outside their own columns, so only the replicator rows pick up the nonzero $I,T$-entries $\mp\kappa$, and this one-way coupling does not feed back into $I,T$ themselves. So the remaining $6\times 6$ block (rows/columns $I,T,R,x_V,x_A,x_N$, with $x_N$ already isolated by its own diagonal entry $a$) stays block triangular, with three pieces: $J_{IT}$ (evaluated at $x_A=1-p$) as its leading block; $R$ contributing $-\omega-\lambda$; and the $2\times 2$ replicator sub-block in $(x_V,x_A)$,

$$\begin{pmatrix}
ap-\lambda & ap\\
a(1-p) & a(1-p)-\lambda
\end{pmatrix}.$$

This sub-block has trace $a$ and determinant $ap \cdot a(1-p) - ap \cdot a(1-p) = 0$ — the off-diagonal products cancel exactly, since both entries in each column share the common factor $a$ — so its eigenvalues are 0 and $a$. Collecting every factor,

$$\det\big(J(DFE_4) - \lambda \mathbb{I}\big) = (-\lambda)(-\nu p - \lambda) \det\big(J_{IT} - \lambda \mathbb{I}\big)(-\omega - \lambda)\, \lambda(a - \lambda)\,(a - \lambda),$$

so that

$$\lambda = 0\ (\times 2), \quad -\omega, \quad -\nu p, \quad a\ (\times 2), \quad \lambda_{1,2}\big(J_{IT}\big), \tag{S2.38}$$

with $J_{IT}$ evaluated at $x_A = 1 - p$. The two zero eigenvalues come from the conservation law $S + V + I + T + R = 1$ and from moving along the line of equilibria in $p$. One copy of $a$ is the transverse-to-simplex mode and is discarded. Since $a > 0$, $DFE_4$ is unstable whenever it exists. The mechanism is the same as before: the two protective strategies are exactly tied with each other, but both remain worse than doing nothing when no infection is circulating, so the non-protecting strategy grows at rate $a$.

##### S2.3.6 Summary

Collectively, $DFE_2$ and $DFE_3$ are unstable for all admissible parameter values, and $DFE_4$, whenever it exists, is unstable as well, since each possesses a strictly positive behavioral eigenvalue. Only $DFE_1$, in which the entire population is inclined towards the non-protective strategy, can be stable, and its stability requires $\mathcal{R}_c < 1$. Thus, the condition for epidemiological control and the condition for behavioral stability are distinct: $\mathcal{R}_c < 1$ prevents infection from invading a disease-free state, but does not by itself guarantee persistence of a protective behavioral strategy.

For the parameter values used in the simulations,

$$\beta(1 - \varepsilon_V) > \gamma,$$

so $\mathcal{R}_c > 1$ throughout the $DFE_1$ line and no disease-free equilibrium is locally stable. This is consistent with the endemic states observed numerically.

### S3 Endemic equilibria and reduction to $\mathcal{F}(Q, x_V, x_A) = 0$

#### S3.1 Endemic equilibria

An endemic equilibrium is characterized by a strictly positive infected component, $I^* > 0$, together with vanishing derivatives of both the epidemiological and behavioral subsystems. Let

$$E^* = (S^*, V^*, I^*, T^*, R^*, x_V^*, x_A^*, x_N^*)$$

denote an endemic equilibrium, subject to

$$S^* + V^* + I^* + T^* + R^* = 1, \qquad x_V^* + x_A^* + x_N^* = 1.$$

For $I^* > 0$, setting the epidemiological equations to zero gives

$$T^* = \frac{\sigma x_A^*}{\gamma_T} I^*,$$

and

$$R^* = \frac{\gamma + \sigma x_A^*}{\omega} I^*.$$

Substitution into the equilibrium condition for the susceptible compartment yields

$$S^* = \frac{(\gamma + \sigma x_A^*) I^*}{\nu x_V^* + \beta I^* \left(1 + \frac{\sigma x_A^*}{\gamma_T}\right)}.$$

The equilibrium condition for the infected compartment then determines the vaccinated fraction as

$$V^* = \frac{1}{\varepsilon_V} - \frac{I^*}{\varepsilon_V}\left(1 + \frac{\sigma x_A^*}{\gamma_T} + \frac{\gamma + \sigma x_A^*}{\omega}\right) - \frac{\gamma_T}{\beta\varepsilon_V}\frac{(\gamma + \sigma x_A^*)}{(\gamma_T + \sigma x_A^*)}.$$

The remaining epidemiological equilibrium condition reduces to a quadratic equation for the endemic infected fraction,

$$A(I^*)^2 + BI^* + C = 0,$$

where

$$A = (1 - \varepsilon_V)\beta^2\left(\frac{\gamma_T + \sigma x_A^*}{\gamma_T}\right)^2\left(\frac{\gamma_T + \sigma x_A^*}{\gamma_T} + \frac{\gamma + \sigma x_A^*}{\omega}\right), \tag{S3.1}$$

$$B = -(1 - \varepsilon_V)\beta\left(1 + \frac{\sigma x_A^*}{\gamma_T}\right)\left[\beta\left(1 + \frac{\sigma x_A^*}{\gamma_T}\right) - \left(1 + \frac{\sigma x_A^*}{\gamma_T} + \frac{\gamma + \sigma x_A^*}{\omega}\right)\nu x_V^* - (\gamma + \sigma x_A^*)\right], \tag{S3.2}$$

$$C = -\nu x_V^*\left[(1 - \varepsilon_V)\beta\left(1 + \frac{\sigma x_A^*}{\gamma_T}\right) - (\gamma + \sigma x_A^*)\right]. \tag{S3.3}$$

Only roots satisfying

$$I^* > 0, \qquad S^*, V^*, T^*, R^* \geq 0$$

are epidemiologically admissible.

The behavioral components of the endemic equilibrium must additionally satisfy the replicator equilibrium conditions

$$x_i^*\left(f_i^{\mathrm{ind},*} - \bar{f}^*\right) = 0, \qquad i \in \{V, A, N\},$$

together with

$$x_N^* = 1 - x_V^* - x_A^*.$$

Thus, any strategy present with positive equilibrium frequency must have the same perceived payoff as the population mean, while a strategy absent at equilibrium need not satisfy payoff equality. The endemic equilibria of the fully coupled system are therefore obtained by combining the epidemiological equilibrium relations above with the behavioral equilibrium conditions.

The complete algebraic characterization of the endemic equilibria, including the detailed reduction of the equilibrium equations, is given in Section S3.2.

#### S3.2 Complete algebraic characterisation of the endemic equilibria

An endemic equilibrium is a fixed point of the coupled system with $I^* \neq 0$: we impose the same eight equilibrium conditions (S2.5)–(S2.12) as in Section S2.2, but this time *without* setting $I = T = 0$. We solve the five epidemiological equations for $T^*, R^*, S^*, V^*$ in terms of $I^*$, $x_V^*$ and $x_A^*$, and then close the system to obtain a single polynomial equation for $I^*$ alone; the behavioral equilibrium conditions (S2.10)–(S2.12) are treated separately at the end.

Setting $\dot{T} = 0$ in (S2.8) gives directly

$$\sigma x_A^* I^* - \gamma_T T^* = 0 \quad \Longrightarrow \quad T^* = \frac{\sigma x_A^*}{\gamma_T} I^*.$$

Setting $\dot{R} = 0$ in (S2.9) and substituting $T^*$ above,

$$\gamma I^* + \gamma_T T^* - \omega R^* = 0 \quad \Longrightarrow \quad \gamma I^* + \sigma x_A^* I^* - \omega R^* = 0 \quad \Longrightarrow \quad R^* = \frac{\gamma + \sigma x_A^*}{\omega} I^*.$$

Setting $\dot{I} = 0$ in (S2.7),

$$\beta\big[S^* + (1 - \varepsilon_V)V^*\big](I^* + T^*) - (\gamma + \sigma x_A^*)I^* = 0 \quad \Longrightarrow \quad S^* + (1 - \varepsilon_V)V^* = \frac{(\gamma + \sigma x_A^*)I^*}{\beta(I^* + T^*)}.$$

Substituting $T^* = \dfrac{\sigma x_A^*}{\gamma_T} I^*$ from above,

$$I^* + T^* = I^* + \frac{\sigma x_A^*}{\gamma_T} I^* = \frac{\gamma_T + \sigma x_A^*}{\gamma_T} I^*,$$

so that

$$S^* + (1 - \varepsilon_V)V^* = \frac{(\gamma + \sigma x_A^*) I^*}{\beta \left( \dfrac{\gamma_T + \sigma x_A^*}{\gamma_T} \right) I^*} = \frac{(\gamma + \sigma x_A^*)\gamma_T}{\beta(\gamma_T + \sigma x_A^*)}. \tag{S3.4}$$

From the normalization $S^* + V^* + I^* + T^* + R^* = 1$, using $T^* = \dfrac{\sigma x_A^*}{\gamma_T} I^*$ and $R^* = \dfrac{\gamma + \sigma x_A^*}{\omega} I^*$ from above,

$$S^* + V^* = 1 - I^* - T^* - R^* = 1 - I^* \left( 1 + \frac{\sigma x_A^*}{\gamma_T} + \frac{\gamma + \sigma x_A^*}{\omega} \right). \tag{S3.5}$$

Subtracting (S3.4) from (S3.5) eliminates $S^*$:

$$\bigl(S^* + V^*\bigr) - \bigl(S^* + (1 - \varepsilon_V)V^*\bigr) = \left[ 1 - I^* \left( 1 + \frac{\sigma x_A^*}{\gamma_T} + \frac{\gamma + \sigma x_A^*}{\omega} \right) \right] - \frac{(\gamma + \sigma x_A^*)\gamma_T}{\beta(\gamma_T + \sigma x_A^*)},$$

and since $V^* - (1 - \varepsilon_V)V^* = \varepsilon_V V^*$,

$$\varepsilon_V V^* = 1 - I^* \left( 1 + \frac{\sigma x_A^*}{\gamma_T} + \frac{\gamma + \sigma x_A^*}{\omega} \right) - \frac{(\gamma + \sigma x_A^*)\gamma_T}{\beta(\gamma_T + \sigma x_A^*)}. \tag{S3.6}$$

Since $\varepsilon_V > 0$,

$$V^* = \frac{1}{\varepsilon_V} \left[ 1 - I^* \left( 1 + \frac{\sigma x_A^*}{\gamma_T} + \frac{\gamma + \sigma x_A^*}{\omega} \right) - \frac{(\gamma + \sigma x_A^*)\gamma_T}{\beta(\gamma_T + \sigma x_A^*)} \right]. \tag{S3.7}$$

Setting $\dot{S} = 0$ in (S2.5),

$$-\beta S^*(I^* + T^*) + \omega R^* - \nu x_V^* S^* = 0 \quad \Longrightarrow \quad S^*\bigl[\beta(I^* + T^*) + \nu x_V^*\bigr] = \omega R^*.$$

Substituting $\omega R^* = (\gamma + \sigma x_A^*) I^*$ from $R^*$ above, and $I^* + T^* = \dfrac{\gamma_T + \sigma x_A^*}{\gamma_T} I^*$ from before,

$$S^* \left[ \beta \left( \frac{\gamma_T + \sigma x_A^*}{\gamma_T} \right) I^* + \nu x_V^* \right] = (\gamma + \sigma x_A^*) I^*, \tag{S3.8}$$

so that

$$S^* = \frac{(\gamma + \sigma x_A^*) I^*}{\nu x_V^* + \beta \left( \dfrac{\gamma_T + \sigma x_A^*}{\gamma_T} \right) I^*}. \tag{S3.9}$$

Equations (S3.4) and (S3.7) give a second, independent expression for $S^*$ (via $S^* = [S^* + (1 - \varepsilon_V)V^*] - (1 - \varepsilon_V)V^*$); equating it with (S3.9) and clearing denominators closes the system into a single quadratic equation for $I^*$:

$$A(I^*)^2 + BI^* + C = 0, \tag{S3.10}$$

with coefficients

$$A = (1 - \varepsilon_V)\beta^2 \left( \frac{\gamma_T + \sigma x_A^*}{\gamma_T} \right)^2 \left( \frac{\gamma_T + \sigma x_A^*}{\gamma_T} + \frac{\gamma + \sigma x_A^*}{\omega} \right), \tag{S3.11}$$

$$B = -(1 - \varepsilon_V)\beta \left( 1 + \frac{\sigma x_A^*}{\gamma_T} \right) \left[ \beta \left( 1 + \frac{\sigma x_A^*}{\gamma_T} \right) - \left( 1 + \frac{\sigma x_A^*}{\gamma_T} + \frac{\gamma + \sigma x_A^*}{\omega} \right) \nu x_V^* - (\gamma + \sigma x_A^*) \right], \tag{S3.12}$$

$$C = -\nu x_V^* \left[ (1 - \varepsilon_V)\beta \left( 1 + \frac{\sigma x_A^*}{\gamma_T} \right) - (\gamma + \sigma x_A^*) \right]. \tag{S3.13}$$

**Case 1: $I^* \neq 0$, $T^* = 0$.** From $T^* = \dfrac{\sigma x_A^*}{\gamma_T} I^*$, imposing $T^* = 0$ with $I^* \neq 0$ requires $\sigma x_A^* = 0$. Since $\sigma > 0$, this forces

$$x_A^* = 0. \tag{S3.14}$$

**Case 1.1: $x_V^* = 1$, $x_N^* = 0$.** Substituting $x_A^* = 0$ and $x_V^* = 1$ into $T^*$, $R^*$, $S^*$ and $V^*$ above gives every compartment in terms of $I^*$ alone:

$$T^* = 0, \tag{S3.15}$$

$$R^* = \frac{\gamma}{\omega} I^*, \tag{S3.16}$$

$$S^* = \frac{\gamma I^*}{\nu + \beta I^*}, \tag{S3.17}$$

$$V^* = \frac{1}{\varepsilon_V} \left[ 1 - I^* \left( 1 + \frac{\gamma}{\omega} \right) - \frac{\gamma}{\beta} \right]. \tag{S3.18}$$

Substituting $x_A^* = 0$ and $x_V^* = 1$ into the coefficients of the quadratic (S3.10) gives

$$A = (1 - \varepsilon_V)\beta^2 \left( 1 + \frac{\gamma}{\omega} \right), \tag{S3.19}$$

$$B = -(1 - \varepsilon_V)\beta \left[ \beta - \gamma - \left( 1 + \frac{\gamma}{\omega} \right) \nu \right], \tag{S3.20}$$

$$C = \nu \big[ \gamma - (1 - \varepsilon_V)\beta \big]. \tag{S3.21}$$

**Case 1.2: $x_V^* = 0$, $x_N^* = 1$.** Substituting $x_A^* = 0$ and $x_V^* = 0$ into the coefficients of the quadratic (S3.10),

$$A = (1 - \varepsilon_V)\beta^2 \left( 1 + \frac{\gamma}{\omega} \right), \tag{S3.22}$$

$$B = -(1 - \varepsilon_V)\beta(\beta - \gamma), \tag{S3.23}$$

$$C = 0. \tag{S3.24}$$

With $C = 0$, (S3.10) factors as $I^*(AI^* + B) = 0$, so either $I^* = 0$ (excluded, since we assumed $I^* \neq 0$) or

$$I^* = -\frac{B}{A} = \frac{(1 - \varepsilon_V)\beta(\beta - \gamma)}{(1 - \varepsilon_V)\beta^2 \left( 1 + \dfrac{\gamma}{\omega} \right)} = \frac{\beta - \gamma}{\beta \left( 1 + \dfrac{\gamma}{\omega} \right)} = \frac{\omega(\beta - \gamma)}{\beta(\gamma + \omega)}. \tag{S3.25}$$

Since $I^* > 0$ is required, this equilibrium exists only when $\beta > \gamma$. Substituting $x_A^* = 0$, $x_V^* = 0$ and (S3.25) into $T^*$, $R^*$, $S^*$ and $V^*$ gives every compartment directly in terms of the parameters:

$$T^* = 0, \tag{S3.26}$$

$$R^* = \frac{\gamma}{\omega} I^* = \frac{\gamma(\beta - \gamma)}{\beta(\gamma + \omega)}, \tag{S3.27}$$

$$S^* = \frac{\gamma}{\beta}, \tag{S3.28}$$

$$V^* = \frac{1}{\varepsilon_V} \left[ 1 - I^* \left( 1 + \frac{\gamma}{\omega} \right) - \frac{\gamma}{\beta} \right] = \frac{1}{\varepsilon_V} \left[ 1 - \left( 1 - \frac{\gamma}{\beta} \right) - \frac{\gamma}{\beta} \right] = 0. \tag{S3.29}$$

Writing the state in the ordering $(S, V, I, T, R, x_V, x_A, x_N)$, this equilibrium is

$$\left( \frac{\gamma}{\beta},\ 0,\ \frac{\omega(\beta - \gamma)}{\beta(\gamma + \omega)},\ 0,\ \frac{\gamma(\beta - \gamma)}{\beta(\gamma + \omega)},\ 0,\ 0,\ 1 \right). \tag{S3.30}$$

**Case 1.3:** $x_A^* = 0$**,** $x_V^*, x_N^* \in (0,1)$**.** Here $x_V^*$ is not fixed to a specific value, so, substituting only $x_A^* = 0$, the compartments are

$$T^* = 0, \tag{S3.31}$$

$$R^* = \frac{\gamma}{\omega} I^*, \tag{S3.32}$$

$$S^* = \frac{\gamma I^*}{\nu x_V^* + \beta I^*}, \tag{S3.33}$$

$$V^* = \frac{1}{\varepsilon_V} \left[ 1 - I^* \left( 1 + \frac{\gamma}{\omega} \right) - \frac{\gamma}{\beta} \right]. \tag{S3.34}$$

Substituting $x_A^* = 0$ (with $x_V^*$ left symbolic) into the coefficients of the quadratic (S3.10),

$$A = (1 - \varepsilon_V)\beta^2 \left( 1 + \frac{\gamma}{\omega} \right), \tag{S3.35}$$

$$B = -(1 - \varepsilon_V)\beta \left[ \beta - \gamma - \left( 1 + \frac{\gamma}{\omega} \right) \nu x_V^* \right], \tag{S3.36}$$

$$C = \nu x_V^* \big[ \gamma - (1 - \varepsilon_V)\beta \big]. \tag{S3.37}$$

Since $x_V^*, x_N^* > 0$ and $x_A^* = 0$, the replicator equations (S2.10) and (S2.12) require, exactly as in case (iii) of Section S2.2.1, that the bracketed factors vanish, giving

$$f_V^{\text{ind}} = f_N^{\text{ind}}. \tag{S3.38}$$

Unlike the disease-free case, $f_V^{\text{ind}}$ and $f_N^{\text{ind}}$ are now evaluated at $I = I^* \neq 0$, $T = 0$, so the exposure terms $\eta_V = (1 - \varepsilon_V)I^*$ and $\eta = I^*$ no longer vanish; this equilibrium exists only along the parameter values satisfying (S3.38).

**Case 2:** $I^* \neq 0$**,** $T^* \neq 0$**.** From $T^* = \dfrac{\sigma x_A^*}{\gamma_T} I^*$, imposing $T^* \neq 0$ with $I^* \neq 0$ requires $\sigma x_A^* \neq 0$. Since $\sigma > 0$, this forces

$$x_A^* \neq 0, \qquad \text{i.e.} \qquad x_A^* \in (0, 1]. \tag{S3.39}$$

**Case 2.1:** $x_A^* = 1$**.** Since $x_V^* + x_A^* + x_N^* = 1$ and $x_V^*, x_N^* \geq 0$, $x_A^* = 1$ forces

$$x_V^* = 0, \qquad x_N^* = 0. \tag{S3.40}$$

Substituting $x_A^* = 1$ and $x_V^* = 0$ into the coefficients of the quadratic (S3.10),

$$A = (1 - \varepsilon_V)\beta^2 \left( \frac{\gamma_T + \sigma}{\gamma_T} \right)^2 \left( \frac{\gamma_T + \sigma}{\gamma_T} + \frac{\gamma + \sigma}{\omega} \right), \tag{S3.41}$$

$$B = -(1 - \varepsilon_V)\beta \left( \frac{\gamma_T + \sigma}{\gamma_T} \right) \left[ \beta \left( \frac{\gamma_T + \sigma}{\gamma_T} \right) - (\gamma + \sigma) \right], \tag{S3.42}$$

$$C = 0. \tag{S3.43}$$

As in Case 1.2, $x_V^* = 0$ gives $C = 0$, so (S3.10) factors as $I^*(AI^* + B) = 0$; the nontrivial root is

$$\begin{aligned}
I^* &= -\frac{B}{A} = \frac{\gamma_T \omega \big[ \beta(\gamma_T + \sigma) - \gamma_T(\gamma + \sigma) \big]}{\beta(\gamma_T + \sigma) \big[ \gamma_T(\gamma + \sigma) + \omega(\gamma_T + \sigma) \big]} \\
&= \frac{\omega \big[ \beta(\gamma_T + \sigma) - \gamma_T(\gamma + \sigma) \big]}{\beta(\gamma_T + \sigma) \left[ (\gamma + \sigma) + \omega \left( \dfrac{\gamma_T + \sigma}{\gamma_T} \right) \right]} \\
&= \frac{\beta(\gamma_T + \sigma) - \gamma_T(\gamma + \sigma)}{\beta(\gamma_T + \sigma) \left[ \dfrac{\gamma + \sigma}{\omega} + \dfrac{\gamma_T + \sigma}{\gamma_T} \right]}.
\end{aligned} \tag{S3.44}$$

Since $I^* > 0$ is required, this equilibrium exists only when $\beta(\gamma_T + \sigma) > \gamma_T(\gamma + \sigma)$. Substituting $x_A^* = 1$, $x_V^* = 0$ and (S3.44) into $T^*$, $R^*$, $S^*$ and $V^*$ gives

$$T^* = \frac{\sigma}{\gamma_T} I^* = \frac{\sigma\omega\big[\beta(\gamma_T + \sigma) - \gamma_T(\gamma + \sigma)\big]}{\beta(\gamma_T + \sigma)\big[\gamma_T(\gamma + \sigma) + \omega(\gamma_T + \sigma)\big]}, \tag{S3.45}$$

$$R^* = \frac{\gamma + \sigma}{\omega} I^* = \frac{\gamma_T(\gamma + \sigma)\big[\beta(\gamma_T + \sigma) - \gamma_T(\gamma + \sigma)\big]}{\beta(\gamma_T + \sigma)\big[\gamma_T(\gamma + \sigma) + \omega(\gamma_T + \sigma)\big]}, \tag{S3.46}$$

$$S^* = \frac{\gamma_T(\gamma + \sigma)}{\beta(\gamma_T + \sigma)}, \tag{S3.47}$$

$$V^* = 0. \tag{S3.48}$$

As in Case 1.2, $S^*$ is constant (independent of $I^*$) and $V^*$ vanishes identically, since $x_V^* = 0$ removes all inflow into the vaccinated class.

**Case 2.2:** $x_V^*, x_A^* \in (0, 1)$**,** $x_N^* = 0$**.** Since $x_N^* = 0$, the replicator equations (S2.10) and (S2.11) require, as their prefactors are nonzero, that the bracketed factors vanish, giving the knife-edge condition

$$f_V^{\text{ind}} = f_A^{\text{ind}}, \tag{S3.49}$$

now evaluated at $I = I^* \neq 0$, $T = T^* \neq 0$, so that the exposure terms $\eta_V = (1 - \varepsilon_V)(I^* + T^*)$ and $\eta = I^* + T^*$ no longer vanish and $f_V^{\text{ind}}, f_A^{\text{ind}}$ retain their full dependence on $I^*$ (through $T^*$) and $x_A^*$. Together with the quadratic (S3.10) — whose coefficients $A, B, C$ depend on both $x_V^*$ and $x_A^*$, with $x_A^* = 1 - x_V^*$ here — (S3.49) implicitly determines $(I^*, x_V^*)$. Because $f_V^{\text{ind}}, f_A^{\text{ind}}$ involve the Prelec probability weighting function $w(p) = \exp[-a(-\ln p)^b]$ (main text, Section 2.2), which is transcendental, this system does not reduce to a closed-form expression for $I^*$ or $x_V^*$; the equilibrium is defined implicitly by (S3.10) and (S3.49) together.

**Case 2.3:** $x_A^*, x_N^* \in (0, 1)$**,** $x_V^* = 0$**.** Since $x_V^* = 0$, the coefficient $C$ of the quadratic vanishes as in Cases 1.2 and 2.1, so (S3.10) again factors and

$$I^* = -\frac{B}{A} \tag{S3.50}$$

is an explicit function of $x_A^*$ alone (with $A, B$ evaluated at $x_V^* = 0$). The remaining unknown $x_A^*$ is then fixed by the replicator equations (S2.11) and (S2.12), which require the bracketed factors to vanish since $x_A^*, x_N^* > 0$, giving

$$f_A^{\text{ind}} = f_N^{\text{ind}}, \tag{S3.51}$$

evaluated at $I = I^*(x_A^*) \neq 0$, $T = T^*(x_A^*) \neq 0$. As in Case 2.2, this is a single transcendental equation in the single unknown $x_A^*$ (via the Prelec function inside $f_A^{\text{ind}}, f_N^{\text{ind}}$), with no closed-form solution in general; the equilibrium is defined implicitly by $I^* = -B/A$ together with (S3.51).

**Case 2.4:** $x_V^*, x_A^*, x_N^* \in (0, 1)$**.** With all three prefactors nonzero, the replicator equations (S2.10)–(S2.12) require all three brackets to vanish simultaneously, giving

$$f_V^{\text{ind}} = f_A^{\text{ind}} = f_N^{\text{ind}}, \tag{S3.52}$$

evaluated at $I = I^* \neq 0$, $T = T^* \neq 0$. Together with the quadratic (S3.10), this gives three equations in the three unknowns $I^*, x_V^*, x_A^*$ (with $x_N^* = 1 - x_V^* - x_A^*$). As in Cases 2.2 and 2.3, the transcendental dependence of $f_V^{\text{ind}}, f_A^{\text{ind}}, f_N^{\text{ind}}$ on the Prelec weighting function precludes a closed-form solution; the fully mixed endemic equilibrium is defined only implicitly, by (S3.10) and (S3.52) together, and is in practice located numerically rather than derived in closed form.

**Exhaustiveness.** Cases 1 and 2 partition every endemic equilibrium exactly, since $T^* = 0$ if and only if $x_A^* = 0$. Within Case 1, $x_V^* + x_N^* = 1$ admits exactly three possibilities (1.1–1.3); within Case 2, $x_A^* = 1$ (2.1) or $x_A^* \in (0, 1)$, in which case $x_V^* + x_N^* = 1 - x_A^* > 0$ again admits exactly three possibilities (2.2–2.4). No further cases remain.

#### S3.3 Behavioural thresholds at endemic equilibrium

Although the local centre-manifold calculation excludes a classical behavioural backward bifurcation, the behavioural feedback can still generate nontrivial endemic equilibrium structures. Essentially to answer the question: At an endemic equilibrium, when does an individual have enough perceived infection risk to make vaccination or antibiotic treatment worthwhile compared with doing nothing? These however, can be characterized analytically.

Let us define, $Q = I + T$, which denotes the total infected population and treatment-related infectious burden. Then the payoff differences between vaccination and no protection i.e., $f_V - f_N$, and between antibiotic treatment and no protection, i.e., $f_A - f_N$, are

$$
\begin{aligned}
f_V - f_N &= -d_V + Q\,\delta(\tau_S)G\,\Psi_V, \\
f_A - f_N &= -d_A + Q\,\delta(\tau_S)G\,\Psi_A,
\end{aligned}
$$

where $G = L_S + w(\pi_D)\delta(\tau_D)L_D$, and

$$
\begin{aligned}
\Psi_V &= w(\pi_S) - (1 - \varepsilon_V)w\left((1 - \varepsilon_V)\pi_S\right), \\
\Psi_A &= w(\pi_S) - w\left((1 - \varepsilon_A)\pi_S\right).
\end{aligned}
$$

Since the Prelec weighting function is increasing, $\Psi_V > 0$, and $\Psi_A > 0$ for positive intervention efficacy.

Hence, at endemic equilibrium whenever both $V$ and $N$ are present, the payoff differences are zero, which give further

$$
Q = Q_V \equiv \frac{d_V}{\delta(\tau_S)G\Psi_V}, \tag{S3.53}
$$

whereas whenever both $A$ and $N$ are present,

$$
Q = Q_A \equiv \frac{d_A}{\delta(\tau_S)G\Psi_A}. \tag{S3.54}
$$

Equations (S3.53)–(S3.54) provide an explicit behavioural interpretation of the model. The total infection level at which a protective strategy becomes equally attractive to no protection is determined by intervention cost, perceived risk, perceived severity, and the temporal discounting of the associated consequences.

For a mixed vaccination–antibiotic equilibrium with $x_N = 0$, the condition is instead

$$
f_V = f_A.
$$

Using the same payoff, the corresponding infection threshold is

$$
Q_{VA} = \frac{d_V - d_A}{\delta(\tau_S)G(\Psi_V - \Psi_A)},
$$

provided

$$
(d_V - d_A)(\Psi_V - \Psi_A) > 0.
$$

This is a purely behavioural coexistence condition and explicitly contains the effects of costs, probability weighting, severity perception, and temporal discounting.

#### S3.4 Exact endemic-equilibrium reduction

A useful reduction of the full endemic equilibrium can be obtained without making a quasi-steady-state approximation. Let $h_A = 1 + \frac{\sigma x_A}{\gamma_T}$. Since $Q = I + T$, the equilibrium condition for $T$ gives $0 = \sigma x_A I^* - \gamma_T T^*$, and we have

$$
I^* = \frac{Q^*}{h_A}, \qquad T^* = \frac{\sigma x_A}{\gamma_T}\frac{Q^*}{h_A}. \qquad R^* = \frac{\gamma + \sigma x_A}{\omega}\frac{Q^*}{h_A}.
$$

The susceptible and vaccinated equilibrium equations yield

$$
S^* = \frac{(\gamma + \sigma x_A)Q^*}{h_A(\beta Q^* + \nu x_V)}, \qquad V^* = \frac{\nu x_V(\gamma + \sigma x_A)}{(1 - \varepsilon_V)\beta h_A(\beta Q^* + \nu x_V)}.
$$

Substitution into the population normalization condition $S^* + V^* + I^* + T^* + R^* = 1$ gives the single epidemiological equilibrium relation

$$\mathcal{F}(Q, x_V, x_A) = 0, \tag{S3.55}$$

where

$$\mathcal{F} = \frac{(\gamma + \sigma x_A)Q}{h_A(\beta Q + \nu x_V)} \left[ 1 + \frac{\nu x_V}{(1 - \varepsilon_V)\beta Q} \right] + Q + \frac{(\gamma + \sigma x_A)Q}{\omega h_A} - 1.$$

Equation (S3.55), together with the appropriate behavioural equilibrium condition, provides a convenient reduced description of all admissible endemic equilibria.

### S4 Forward bifurcation at the disease-free state: centre-manifold analysis

We next investigate whether the coupled epidemiological–behavioural system can exhibit any backward bifurcation. In particular, we distinguish between (i) a classical local backward bifurcation emerging from a disease-free equilibrium (DFE) at the invasion threshold and (ii) a saddle-node endemic equilibrium that may coexist with a locally stable DFE. This distinction is important because the behavioural variables in the present formulation evolve according to replicator dynamics and are themselves part of the dynamical system.

#### S4.1 Disease-free equilibrium and the centre subspace

Consider the disease-free family

$$DFE_1(p) = (p, 1 - p, 0, 0, 0, 0, 0, 1), \qquad 0 \leq p \leq 1,$$

introduced in Section 3.2 of the main text. As $0 \leq p \leq 1$, we have a continuous line of disease-free equilibria. Note that at the DFE, the perceived payoffs are as follows

$$f_V^0 = -\delta(\tau_V)c_V, \qquad f_A^0 = -\delta(\tau_A)c_A, \qquad f_N^0 = 0,$$

which indicates individuals have no perceived disease-related benefit from protection when there is no infection risk, but they still incur its cost. We define

$$d_V = \delta(\tau_V)c_V > 0, \qquad d_A = \delta(\tau_A)c_A > 0.$$

The behavioural equations linearized near the DFE, become

$$\dot{x}_V = -d_V x_V + \mathcal{O}(2), \qquad \dot{x}_A = -d_A x_A + \mathcal{O}(2), \tag{S4.1}$$

where $\mathcal{O}(2)$ represents terms of second or higher order in the small perturbations. Consequently, the eigenvalues at the DFE

$$\lambda_V = -d_V < 0, \qquad \lambda_A = -d_A < 0.$$

This means that the behavioural variables $x_V$ and $x_A$ are locally stable directions at the DFE.

Now, the infected subsystem at the DFE is

$$\begin{pmatrix} \dot{I} \\ \dot{T} \end{pmatrix} = \begin{pmatrix} \beta D(p) - \gamma & \beta D(p) \\ 0 & -\gamma_T \end{pmatrix} \begin{pmatrix} I \\ T \end{pmatrix},$$

where

$$D(p) = p + (1 - \varepsilon_V)(1 - p) = 1 - \varepsilon_V(1 - p).$$

Note that $D(p)$ represents the effective fraction of the population susceptible to infection, accounting for vaccine protection. Hence the reproduction number along the DFE family is

$$\mathcal{R}_c(p) = \frac{\beta D(p)}{\gamma}.$$

The epidemiological eigenvalue crosses zero when $\mathcal{R}_c(p) = 1$, which gives

$$\beta = \beta_c(p) = \frac{\gamma}{D(p)}.$$

We should note that $DFE_1$ is a line of equilibria. Consequently, at $\mathcal{R}_c = 1$ there are two centre directions, namely, one corresponding to displacement along the disease-free line and the other corresponding to invasion by infection. The central implication is that the protective behavioural variables do not provide additional centre directions at the disease-free invasion threshold.

#### S4.2 Local centre manifold

We now investigate whether a classical local backward bifurcation can occur near the disease-free equilibrium (DFE). To examine the centre dynamics, consider the subspace

$$x_V = x_A = 0, \qquad T = 0.$$

This is an invariant behavioural-free subspace, as the population has no inclination towards vaccination or antibiotic treatment, and there are no individuals in the treated-infection compartment. Note that it isolates the infection dynamics from the behavioural dynamics. We introduce

$$z = V, \qquad u = I, \qquad S = 1 - z - u - R.$$

On this invariant subspace,

$$\dot{z} = -(1 - \varepsilon_V)\beta z u, \tag{S4.2}$$

$$\dot{u} = [\beta(1 - \varepsilon_V z - u - R) - \gamma]\, u, \tag{S4.3}$$

$$\dot{R} = \gamma u - \omega R. \tag{S4.4}$$

Note that, in this subspace, vaccinated individuals can still become infected, but their susceptibility is reduced by the factor $1 - \varepsilon_V$. Since there is no new vaccination uptake on this subspace ($x_V = 0$), the vaccinated fraction can only decrease through infection. At the critical point, let

$$z_0 = 1 - p, \qquad \beta = \beta_c + \mu,$$

where the bifurcation parameter $\mu$ measures the distance from the critical transmission rate $\beta_c$.

Writing $y = z - z_0$ for the displacement along the disease-free family, we seek the centre manifold as a graph $R = h(u, y, \mu)$. Since $R = 0$ at the DFE, the expansion of $h$ begins with terms that vanish there; the most general expansion through second order is

$$h(u, y, \mu) = au + by + c\mu + Au^2 + Buy + Cy^2 + D\mu u + E\mu y + F\mu^2 + \cdots.$$

The disease-free family consists of equilibria with $u = 0$, $R = 0$, and arbitrary nearby $z$. Thus the centre manifold must contain this family. Consequently,

$$h(0, y, 0) = 0,$$

which implies $b = C = 0$. Similarly, the DFE remains an equilibrium at the threshold for nearby values of $y$, so there is no term proportional to $\mu$ alone. The expansion can therefore be written as

$$R = h(u, y, \mu) = au + \mathcal{O}(u^2, \mu u, yu) = au + \mathcal{O}(2), \qquad y = z - z_0.$$

The centre-manifold invariance condition gives

$$\dot{R} = h_u \dot{u} + h_y \dot{y}.$$

At the critical point, $\dot{u}$ has no linear term, since $\beta_c D(p) - \gamma = 0$. The equation for $\dot{y}$ does contain the linear term $-(1 - \varepsilon_V)\beta_c z_0 u$; however, since $h(0, y, \mu) = 0$ for all $y$ and $\mu$, the coefficient $h_y$ is itself $\mathcal{O}(u)$, so that $h_y \dot{y} = \mathcal{O}(u^2)$. Hence $\dot{R} = \mathcal{O}(2)$. Substituting the expansion into equation (S4.4), we obtain

$$\dot{R} = \gamma u - \omega R = (\gamma - \omega a)u + \mathcal{O}(2).$$

Equating the coefficient of $u$ to zero yields

$$a = \frac{\gamma}{\omega}.$$

Consequently, the centre-manifold approximation is

$$R = \frac{\gamma}{\omega} u + \mathcal{O}\left(u^2, \mu u, (z - z_0)u\right).$$

Thus $y = 0$ corresponds to the selected DFE, while $y \neq 0$ represents a small displacement along the disease-free family. Substituting the centre-manifold expression for $R$ into the equations gives the reduced dynamics:

$$\dot{y} = -(1 - \varepsilon_V)\beta_c z_0 u + \mathcal{O}\left(u^2, \mu u, yu\right), \tag{S4.5}$$

$$\dot{u} = \left[D(p)\mu - \beta_c \varepsilon_V y - \beta_c \left(1 + \frac{\gamma}{\omega}\right) u\right] u + \mathcal{O}\left(u^3, \mu u^2, yu^2\right). \tag{S4.6}$$

While, the term $D(p)\mu u$ determines how the infection changes as the transmission rate crosses the threshold, the term involving $y$ captures the influence of a small change in vaccination coverage. Finally, the term proportional to $u^2$ describes the leading nonlinear limitation on infection growth. Equation (S4.6) shows that the quadratic coefficient in the infection direction is

$$a_{\mathrm{CM}} = -\beta_c \left(1 + \frac{\gamma}{\omega}\right) < 0. \tag{S4.7}$$

This indicates the system opposes infection growth as $u$ increases. In the usual transcritical bifurcation normal form, a negative quadratic coefficient of this kind is associated with a forward bifurcation, rather than a local backward bifurcation. However, the negative coefficient alone should not be interpreted as a universal proof that no backward bifurcation can occur anywhere in the full model. The conclusion here concerns the local centre-manifold reduction under the stated restriction. In particular, on the fully susceptible boundary $p = 1$, for which $z_0 = 0$ and $\beta_c = \gamma$, the infection equation reduces to the standard transcritical normal form

$$\dot{u} = \mu u - \gamma \left(1 + \frac{\gamma}{\omega}\right) u^2 + \mathcal{O}(u^3, \mu u^2).$$

Thus, the endemic branch emerging from this disease-free state is the familiar local form of a forward transcritical bifurcation.

Interestingly and importantly, the behavioural variables do not enter (S4.6) at quadratic order. Indeed, from the above section (S4.1), both $x_V$ and $x_A$ are stable variables and their equations contain the corresponding variables multiplicatively. Hence the local centre manifold containing the DFE satisfies

$$x_V = x_A = 0$$

locally. The Prelec parameters $a, b$, the present-bias parameter $k$, the perceived intervention costs $c_V, c_A$, and the perceived severity parameters therefore do not occur in the local normal-form coefficient (S4.7).

There is also a simple global argument that rules out a classical backward bifurcation below $\beta/\gamma = 1$. Let

$$Y = I + T.$$

Using equations (3)–(4) of the model gives

$$\dot{Y} = \beta \left[S + (1 - \varepsilon_V)V\right] Y - \gamma I - \gamma_T T. \tag{S4.8}$$

Since

$$S + (1 - \varepsilon_V)V \leq 1$$

and the model assumes $\gamma_T \geq \gamma$,

$$\dot{Y} \leq (\beta - \gamma)Y.$$

Consequently,

$$\beta < \gamma \quad \Longrightarrow \quad \dot{Y} < 0 \quad \text{for every } Y > 0.$$

Therefore an endemic equilibrium with $I^* > 0$ cannot exist when $\beta/\gamma < 1$. A classical backward bifurcation below the intrinsic transmission threshold is consequently impossible under the present assumptions.

### S5 Saddle-node conditions on the behavioural faces

A genuine backward-bifurcation scenario would require an endemic equilibrium to persist in a parameter region where the DFE is locally stable. We therefore examine whether the endemic equilibria can undergo a saddle-node bifurcation on each of the three behavioural faces: vaccination–no protection ($V$–$N$), antibiotic treatment–no protection ($A$–$N$), and vaccination–antibiotic treatment ($V$–$A$). On each face, the appropriate behavioural equilibrium condition fixes the total infected fraction $Q$, and the endemic equilibria are the zeros of the equilibrium relation $\mathcal{F}$ of (S3.55) restricted to that face. A saddle-node requires the simultaneous conditions

$$\mathcal{F} = 0, \qquad \frac{\partial \mathcal{F}}{\partial z} = 0,$$

where $z$ is the remaining independent behavioural variable after the behavioural equilibrium condition has been imposed, together with the nondegeneracy conditions

$$\frac{\partial^2 \mathcal{F}}{\partial z^2} \neq 0, \qquad \frac{\partial \mathcal{F}}{\partial \mu} \neq 0,$$

where $\mu$ is the bifurcation parameter. Sections S5.1 and S5.2 set up the reduced system, the payoff differences and the full Jacobian; Sections S5.3–S5.5 then analyse each face in turn.

#### S5.1 Reduced system and payoff differences

Since the epidemiological variables satisfy the conservation law

$$S + V + I + T + R = 1,$$

we eliminate $R$ according to

$$R = 1 - S - V - I - T.$$

This removes the trivial zero eigenvalue associated with the conservation law. The independent state vector is therefore

$$X = (S, V, I, T, x_V, x_A)^{\mathsf{T}}, \qquad x_N = 1 - x_V - x_A.$$

For notational convenience, define $Q = I + T$ and $K = \beta\,[S + (1 - \varepsilon_V)V]$. The reduced epidemiological system is

$$
\begin{aligned}
\dot{S} &= -\beta S Q + \omega(1 - S - V - I - T) - \nu x_V S, \\
\dot{V} &= \nu x_V S - (1 - \varepsilon_V)\beta V Q, \\
\dot{I} &= K Q - (\gamma + \sigma x_A) I, \\
\dot{T} &= \sigma x_A I - \gamma_T T.
\end{aligned}
\tag{S5.1}
$$

**Payoff differences.** We write the payoff differences relative to the non-protective strategy as

$$\Delta_V = f_V^{\text{ind}} - f_N^{\text{ind}}, \qquad \Delta_A = f_A^{\text{ind}} - f_N^{\text{ind}}.$$

With the discounted costs $d_V = \delta(\tau_V)c_V$ and $d_A = \delta(\tau_A)c_A$ (Section S4.1), and with $G$, $\Psi_V$ and $\Psi_A$ as in Section S3.3, the payoff differences derived there are linear in $Q$:

$$\Delta_V = -d_V + \chi_V Q, \qquad \Delta_A = -d_A + \chi_A Q,$$

where

$$\chi_V = \delta(\tau_S)\, G\, \Psi_V, \qquad \chi_A = \delta(\tau_S)\, G\, \Psi_A.$$

Since $\Psi_V > 0$ and $\Psi_A > 0$ (Section S3.3), both $\chi_V$ and $\chi_A$ are positive. In this notation, the infection thresholds of Section S3.3 read

$$Q_V = \frac{d_V}{\chi_V}, \qquad Q_A = \frac{d_A}{\chi_A}, \qquad Q_{VA} = \frac{d_V - d_A}{\chi_V - \chi_A},$$

where $Q_V$ and $Q_A$ are (S3.53) and (S3.54), and $Q_{VA}$ is positive if and only if

$$(d_V - d_A)(\chi_V - \chi_A) > 0, \tag{S5.2}$$

which is equivalent to $(d_V - d_A)(\Psi_V - \Psi_A) > 0$.

Since $x_V + x_A + x_N = 1$, the average payoff can be expressed relative to the no-protection payoff as

$$\begin{aligned} \bar{f} &= x_V f_V^{\mathrm{ind}} + x_A f_A^{\mathrm{ind}} + x_N f_N^{\mathrm{ind}} \\ &= f_N^{\mathrm{ind}} + x_V \Delta_V + x_A \Delta_A. \end{aligned}$$

Using the replicator equation $\dot{x}_V = x_V(f_V^{\mathrm{ind}} - \bar{f})$, we obtain

$$\begin{aligned} \dot{x}_V &= x_V \left[ f_V^{\mathrm{ind}} - f_N^{\mathrm{ind}} - x_V \Delta_V - x_A \Delta_A \right] \\ &= x_V \left[ \Delta_V - x_V \Delta_V - x_A \Delta_A \right], \end{aligned}$$

so that

$$\dot{x}_V = x_V \left[ (1 - x_V)\Delta_V - x_A \Delta_A \right], \qquad \dot{x}_A = x_A \left[ (1 - x_A)\Delta_A - x_V \Delta_V \right],$$

the second equation following in the same way. This form is particularly useful because all dependence of the behavioural equations on the epidemiological state occurs through $Q = I + T$.

#### S5.2 Full Jacobian

Let

$$q = x_V, \qquad r = x_A.$$

The Jacobian of the six-dimensional reduced system is

$$J = \begin{pmatrix} J_E & J_{EB} \\ J_{BE} & J_B \end{pmatrix},$$

where

$$J_E = \begin{pmatrix} -\beta Q - \omega - \nu q & -\omega & -\beta S - \omega & -\beta S - \omega \\ \nu q & -(1 - \varepsilon_V)\beta Q & -(1 - \varepsilon_V)\beta V & -(1 - \varepsilon_V)\beta V \\ \beta Q & \beta(1 - \varepsilon_V)Q & K - \gamma - \sigma r & K \\ 0 & 0 & \sigma r & -\gamma_T \end{pmatrix},$$

$$J_{EB} = \begin{pmatrix} -\nu S & 0 \\ \nu S & 0 \\ 0 & -\sigma I \\ 0 & \sigma I \end{pmatrix}.$$

Since

$$\frac{\partial \Delta_V}{\partial I} = \frac{\partial \Delta_V}{\partial T} = \chi_V, \qquad \frac{\partial \Delta_A}{\partial I} = \frac{\partial \Delta_A}{\partial T} = \chi_A,$$

the epidemiological-to-behavioural block is

$$J_{BE} = \begin{pmatrix} 0 & 0 & q\left[(1 - q)\chi_V - r\chi_A\right] & q\left[(1 - q)\chi_V - r\chi_A\right] \\ 0 & 0 & r\left[(1 - r)\chi_A - q\chi_V\right] & r\left[(1 - r)\chi_A - q\chi_V\right] \end{pmatrix},$$

and the behavioural block is

$$J_B = \begin{pmatrix} (1 - 2q)\Delta_V - r\Delta_A & -q\Delta_A \\ -r\Delta_V & (1 - 2r)\Delta_A - q\Delta_V \end{pmatrix}.$$

Together these give the full Jacobian of the independent six-dimensional epidemiological–behavioural system. A zero eigenvalue occurs when

$$\det J = 0.$$

For each invariant behavioural face considered below, this condition can be reduced to a scalar fold condition. In the face Jacobians below, the subscript $*$ denotes evaluation at the endemic equilibrium on that face.

#### S5.3 $V$–$N$ endemic face

Consider the invariant face

$$x_A = 0, \qquad 0 < x_V = q < 1.$$

A positive equilibrium on this face requires $f_V = f_N$, or equivalently $\Delta_V(Q) = 0$, so that

$$Q = Q_V = \frac{d_V}{\chi_V}.$$

Here $Q_V$ is the infection level at which vaccination and no protection have equal perceived payoffs. At this equilibrium,

$$I^* = Q_V, \qquad T^* = 0, \qquad S^* = \frac{\gamma Q_V}{\beta Q_V + \nu q}, \qquad V^* = \frac{\nu q S^*}{(1 - \varepsilon_V)\beta Q_V}, \qquad R^* = \frac{\gamma Q_V}{\omega}.$$

Setting $x_A = 0$ and $x_V = q$ in (S3.55), the epidemiological normalization gives the scalar endemic equilibrium equation

$$\mathcal{F}_{VN}(q) = \frac{\gamma Q_V}{\beta Q_V + \nu q} \left[ 1 + \frac{\nu q}{(1 - \varepsilon_V)\beta Q_V} \right] + Q_V \left( 1 + \frac{\gamma}{\omega} \right) - 1 = 0.$$

The tangent Jacobian on the $V$–$N$ face, with state vector $(S, V, I, T, q)$, is

$$J_{VN}^{\parallel} = \begin{pmatrix} -\beta Q - \omega - \nu q & -\omega & -\beta S - \omega & -\beta S - \omega & -\nu S \\ \nu q & -(1 - \varepsilon_V)\beta Q & -(1 - \varepsilon_V)\beta V & -(1 - \varepsilon_V)\beta V & \nu S \\ \beta Q & \beta(1 - \varepsilon_V) Q & K - \gamma & K & 0 \\ 0 & 0 & 0 & -\gamma_T & 0 \\ 0 & 0 & q(1 - q)\chi_V & q(1 - q)\chi_V & 0 \end{pmatrix}_* .$$

The omitted $x_A$ direction is transverse to this face. To determine the stability transverse to the $V$–$N$ face, we consider the replicator equation for the antibiotic-treatment strategy,

$$\dot{x}_A = x_A \left[ (1 - x_A)\Delta_A - x_V \Delta_V \right].$$

At the interior $V$–$N$ equilibrium, $x_A^* = 0$, $x_V^* = q$, and $\Delta_V(Q_V) = 0$, since vaccination and no protection yield equal payoffs. Linearizing with respect to a small perturbation in $x_A$ therefore gives

$$\dot{x}_A = \Delta_A(Q_V)\, x_A,$$

so the eigenvalue associated with the transverse $x_A$ direction is

$$\lambda_A^{\perp} = \Delta_A(Q_V) = -d_A + \chi_A Q_V.$$

Thus antibiotic treatment can invade the $V$–$N$ equilibrium if $\lambda_A^{\perp} > 0$.

Under the regularity condition that the epidemiological equilibrium equations can be locally solved for $(S, V, I, T)$ as functions of $q$, the zero-eigenvalue condition of the tangent Jacobian is equivalent to

$$\frac{d\mathcal{F}_{VN}}{dq} = 0.$$

Direct differentiation gives

$$\frac{d\mathcal{F}_{VN}}{dq} = \frac{\varepsilon_V \gamma \nu Q_V}{(1 - \varepsilon_V)(\beta Q_V + \nu q)^2} > 0 \qquad (0 < \varepsilon_V < 1, \quad \gamma, \nu > 0).$$

Consequently, $\mathcal{F}_{VN}$ is strictly increasing in $q$, its derivative cannot vanish, and the $V$–$N$ endemic branch cannot undergo a generic saddle-node bifurcation through variation in vaccination frequency. In particular, the condition $\det J_{VN}^{\parallel} = 0$ cannot be satisfied through a fold for admissible interior parameter values.

#### S5.4 $A$–$N$ endemic face

Next consider

$$x_V = 0, \qquad 0 < x_A = r < 1.$$

A positive equilibrium requires $f_A = f_N$, and hence

$$Q = Q_A = \frac{d_A}{\chi_A}.$$

With

$$h_A(r) = 1 + \frac{\sigma r}{\gamma_T}$$

as in Section S3.4, the endemic equilibrium satisfies

$$I^* = \frac{Q_A}{h_A}, \qquad T^* = \frac{\sigma r}{\gamma_T}\frac{Q_A}{h_A}, \qquad R^* = \frac{(\gamma + \sigma r)Q_A}{\omega h_A}, \qquad S^* = \frac{\gamma + \sigma r}{\beta h_A}.$$

There is no vaccinated population on this face, so $V^* = 0$. Setting $x_V = 0$ and $x_A = r$ in (S3.55), the normalization condition becomes

$$\mathcal{F}_{AN}(r) = \frac{\gamma + \sigma r}{\beta h_A} + Q_A + \frac{(\gamma + \sigma r)Q_A}{\omega h_A} - 1 = 0. \tag{S5.3}$$

The tangent Jacobian, with state vector $(S, V, I, T, r)$, is

$$J_{AN}^{\parallel} = \begin{pmatrix} -\beta Q - \omega & -\omega & -\beta S - \omega & -\beta S - \omega & 0 \\ 0 & -(1 - \varepsilon_V)\beta Q & -(1 - \varepsilon_V)\beta V & -(1 - \varepsilon_V)\beta V & 0 \\ \beta Q & \beta(1 - \varepsilon_V)Q & K - \gamma - \sigma r & K & -\sigma I \\ 0 & 0 & \sigma r & -\gamma_T & \sigma I \\ 0 & 0 & r(1 - r)\chi_A & r(1 - r)\chi_A & 0 \end{pmatrix}_*.$$

The omitted vaccination direction is transverse to the $A$–$N$ face. At $\Delta_A = 0$, its transverse eigenvalue is

$$\lambda_V^{\perp} = \Delta_V(Q_A) = -d_V + \chi_V Q_A.$$

The zero-eigenvalue condition within the $A$–$N$ face is

$$\frac{d\mathcal{F}_{AN}}{dr} = 0.$$

Differentiating (S5.3) gives

$$\frac{d\mathcal{F}_{AN}}{dr} = \frac{\gamma_T \sigma(\gamma_T - \gamma)(\beta Q_A + \omega)}{\beta\omega(\gamma_T + \sigma r)^2}. \tag{S5.4}$$

Since $\gamma_T > \gamma$, this derivative is strictly positive for every $r$, so $\mathcal{F}_{AN}$ is strictly increasing in $r$ and its derivative cannot vanish. The derivative vanishes only in the borderline case

$$\gamma_T = \gamma. \tag{S5.5}$$

The factor $(\gamma_T - \gamma)(\beta Q_A + \omega)$ in (S5.4) does not depend on $r$. Consequently, if (S5.5) holds, then $d\mathcal{F}_{AN}/dr = 0$ for every $r$ on the face, rather than at an isolated turning point. Moreover,

$$\frac{d^2\mathcal{F}_{AN}}{dr^2} = -\frac{2\gamma_T \sigma^2(\gamma_T - \gamma)(\beta Q_A + \omega)}{\beta\omega(\gamma_T + \sigma r)^3},$$

which also vanishes whenever (S5.5) is satisfied. Therefore the $A$–$N$ face does not possess a generic isolated saddle-node: the zero-eigenvalue condition corresponds instead to a degenerate parameter surface.

#### S5.5 $V$–$A$ endemic face

The vaccination–antibiotic face, on which individuals compare the two protective strategies directly, is qualitatively different. Consider

$$x_N = 0, \qquad x_V = q, \qquad x_A = 1 - q, \qquad 0 < q < 1.$$

Since both vaccination and antibiotic treatment are present, the replicator equilibrium condition is $f_V = f_A$, or equivalently $\Delta_V - \Delta_A = 0$. Hence $Q = Q_{VA}$, and a mixed vaccination–antibiotic equilibrium at a positive infection level requires (S5.2).

Define

$$r = 1 - q, \qquad A(q) = \gamma + \sigma(1 - q), \qquad h(q) = 1 + \frac{\sigma(1 - q)}{\gamma_T}, \qquad B(q) = \beta Q_{VA} + \nu q.$$

The endemic equilibrium components are

$$I^* = \frac{Q_{VA}}{h(q)}, \quad T^* = \frac{\sigma(1 - q)}{\gamma_T} \frac{Q_{VA}}{h(q)}, \quad R^* = \frac{A(q)Q_{VA}}{\omega h(q)}, \quad S^* = \frac{A(q)Q_{VA}}{h(q)B(q)}, \quad V^* = \frac{\nu q S^*}{(1 - \varepsilon_V)\beta Q_{VA}}.$$

Setting $x_V = q$, $x_A = 1 - q$ and $Q = Q_{VA}$ in (S3.55), the normalization condition becomes $\mathcal{F}_{VA}(q) = 0$, where

$$\mathcal{F}_{VA}(q) = \frac{A(q)Q_{VA}}{h(q)B(q)} \left[ 1 + \frac{\nu q}{(1 - \varepsilon_V)\beta Q_{VA}} \right] + Q_{VA} + \frac{A(q)Q_{VA}}{\omega h(q)} - 1.$$

For compactness, define

$$C = \frac{\nu}{(1 - \varepsilon_V)\beta Q_{VA}}, \qquad M(q) = \frac{1 + Cq}{B(q)} + \frac{1}{\omega}.$$

Then

$$\mathcal{F}_{VA}(q) = \frac{A(q)Q_{VA}}{h(q)} M(q) + Q_{VA} - 1.$$

The tangent Jacobian on the $V$–$A$ face is obtained by using $x_A = 1 - x_V$ and taking $q = x_V$ as the independent behavioural coordinate. It is

$$J_{VA}^{\parallel} = \begin{pmatrix} -\beta Q - \omega - \nu q & -\omega & -\beta S - \omega & -\beta S - \omega & -\nu S \\ \nu q & -(1 - \varepsilon_V)\beta Q & -(1 - \varepsilon_V)\beta V & -(1 - \varepsilon_V)\beta V & \nu S \\ \beta Q & \beta(1 - \varepsilon_V)Q & K - \gamma - \sigma(1 - q) & K & \sigma I \\ 0 & 0 & \sigma(1 - q) & -\gamma_T & -\sigma I \\ 0 & 0 & q(1 - q)(\chi_V - \chi_A) & q(1 - q)(\chi_V - \chi_A) & 0 \end{pmatrix}_* .$$

The last row follows from

$$\dot{q} = q(1 - q)(\Delta_V - \Delta_A).$$

The zero-eigenvalue condition for the tangent system is

$$\det J_{VA}^{\parallel} = 0 \quad \Longleftrightarrow \quad \frac{d\mathcal{F}_{VA}}{dq} = 0,$$

provided the remaining epidemiological equilibrium equations are regular.

The derivative has a particularly transparent form. Since

$$A'(q) = -\sigma, \qquad h'(q) = -\frac{\sigma}{\gamma_T},$$

we have

$$\frac{d}{dq} \left( \frac{A}{h} \right) = \frac{\sigma(\gamma - \gamma_T)}{\gamma_T h^2}, \qquad M'(q) = \frac{\nu \varepsilon_V}{(1 - \varepsilon_V)B(q)^2}.$$

Consequently,

$$\frac{d\mathcal{F}_{VA}}{dq} = \frac{Q_{VA}}{h^2} \left[ \frac{\sigma(\gamma - \gamma_T)}{\gamma_T} M(q) + A(q)h(q)M'(q) \right]. \tag{S5.6}$$

Since $\gamma < \gamma_T$, the two terms in the bracket of (S5.6) have opposite signs, so, unlike on the $V$–$N$ and $A$–$N$ faces, $d\mathcal{F}_{VA}/dq$ can vanish. The explicit zero-eigenvalue condition on the $V$–$A$ face is

$$A(q)h(q)\frac{\nu\varepsilon_V}{(1-\varepsilon_V)B(q)^2} + \frac{\sigma}{\gamma_T}(\gamma-\gamma_T)M(q) = 0. \tag{S5.7}$$

A generic saddle-node additionally requires $d^2\mathcal{F}_{VA}/dq^2 \neq 0$, where

$$\frac{d^2\mathcal{F}_{VA}}{dq^2} = Q_{VA}\left[\frac{d^2}{dq^2}\left(\frac{A}{h}\right)M + 2\frac{d}{dq}\left(\frac{A}{h}\right)M' + \frac{A}{h}M''\right],$$

with

$$\frac{d^2}{dq^2}\left(\frac{A}{h}\right) = \frac{2\sigma^2(\gamma-\gamma_T)}{\gamma_T^2h^3}, \qquad M''(q) = -\frac{2\nu^2\varepsilon_V}{(1-\varepsilon_V)B(q)^3}.$$

A saddle-node on the $V$–$A$ face is therefore determined by

$$\mathcal{F}_{VA}(q) = 0, \qquad \frac{d\mathcal{F}_{VA}}{dq} = 0, \qquad \frac{d^2\mathcal{F}_{VA}}{dq^2} \neq 0, \qquad 0 < q < 1, \tag{S5.8}$$

with $Q = Q_{VA}$ satisfying (S5.2). The first condition enforces the epidemiological equilibrium, the second identifies a fold, the third ensures nondegeneracy, and the restriction $0 < q < 1$ ensures that both vaccination and antibiotic strategies are present at the equilibrium.

Finally, because the $V$–$A$ face is the boundary $x_N = 0$, stability against invasion by the non-protective strategy is determined by the transverse eigenvalue

$$\lambda_N^{\perp} = f_N - f_V = -\Delta_V(Q_{VA}) = -\Delta_A(Q_{VA}).$$

Thus the mixed $V$–$A$ equilibrium is locally resistant to invasion by $N$ when

$$\Delta_V(Q_{VA}) > 0.$$

Taken together, among the three invariant behavioural faces, the $V$–$A$ face is the natural candidate for a nondegenerate saddle-node bifurcation. A classical backward bifurcation, by contrast, would require a stable endemic equilibrium to emerge from the DFE on the side $\mathcal{R}_c < 1$ through a local saddle-node or a subcritical transcritical bifurcation. Such a mechanism is excluded locally in the present model, because the centre-manifold coefficient (S4.7) is strictly negative and the behavioural variables are locally stable at the DFE.

### S6 Behavioural interpretation and the explicit $V$–$A$ saddle-node condition

#### S6.1 Behavioural interpretation

The analysis of Section S5 gives a direct interpretation of the possible bifurcation structure in terms of individual decision-making. On the $V$–$N$ face, vaccination becomes attractive relative to no protection when

$$Q > Q_V.$$

The threshold $Q_V$ increases with the perceived cost of vaccination and decreases with the perceived benefit assigned to avoiding severe disease and mortality. Similarly, on the $A$–$N$ face, antibiotic treatment becomes attractive when

$$Q > Q_A.$$

Thus the two thresholds $Q_V$ and $Q_A$ quantify the infection burden required to induce preventive and reactive protective behaviour, respectively.

The $V$–$A$ face is different because individuals compare two protective strategies directly. The switching threshold $Q_{VA}$ depends simultaneously on the relative perceived costs, $d_V - d_A$, and the relative perceived benefits, $\chi_V - \chi_A$, of vaccination and antibiotic treatment. The celerity parameter $k$ enters through the discounted costs $d_V$ and $d_A$, and so modifies the relative attractiveness of preventive and reactive intervention according to the timing of their costs; the certainty parameters $a$ and $b$ enter through the Prelec weights in $\chi_V$ and $\chi_A$, and so alter the perceived benefits associated with avoiding severe disease. These dependences are made explicit in Section S6.2. Unlike the $V$–$N$ and $A$–$N$ faces, the $V$–$A$ face can, in principle, satisfy the saddle-node conditions (S5.8). Such a saddle-node would have a clear behavioural interpretation: two distinct endemic behavioural states could coexist for the same epidemiological parameters, with their existence determined by the nonlinear interaction between perceived risk, intervention cost, and the timing of consequences.

If, moreover, an admissible solution of (S5.8) existed at parameter values for which $\mathcal{R}_c < 1$, the resulting endemic equilibrium would coexist with a locally stable DFE. This would constitute a backward-type endemic response relative to the control reproduction threshold, although it would not be a classical local backward bifurcation from the DFE, which is excluded by the centre-manifold analysis of Section S4.

#### S6.2 Explicit behavioural condition for a $V$–$A$ saddle-node

We now substitute the explicit Prelec probability-weighting function and hyperbolic discounting function into the threshold $Q_{VA}$. This expresses the saddle-node condition on the $V$–$A$ face explicitly in terms of the certainty parameters $(a, b)$ and the celerity parameter $k$. The Prelec probability-weighting function is

$$w(p) = \exp\left[-a(-\ln p)^b\right], \qquad a > 0, \quad b > 0,$$

while the hyperbolic discount function is

$$\delta(\tau) = \frac{1}{1 + k\tau}, \qquad k > 0.$$

For compactness, we write

$$\begin{aligned}
W_S(a, b) &= \exp\left[-a(-\ln \pi_S)^b\right], \\
W_D(a, b) &= \exp\left[-a(-\ln \pi_D)^b\right], \\
W_{SV}(a, b) &= \exp\left[-a\{-\ln[(1 - \varepsilon_V)\pi_S]\}^b\right], \\
W_{SA}(a, b) &= \exp\left[-a\{-\ln[(1 - \varepsilon_A)\pi_S]\}^b\right].
\end{aligned}$$

The discounted perceived intervention costs are

$$d_V = \delta(\tau_V)c_V = \frac{c_V}{1 + k\tau_V}, \qquad d_A = \delta(\tau_A)c_A = \frac{c_A}{1 + k\tau_A},$$

and the discounted perceived loss associated with severe disease and mortality is

$$G(a, b, k) = L_S + \frac{W_D(a, b)L_D}{1 + k\tau_D}.$$

The behavioural benefit coefficients are then

$$\begin{aligned}
\chi_V(a, b, k) &= \frac{G(a, b, k)}{1 + k\tau_S}\left[W_S(a, b) - (1 - \varepsilon_V)W_{SV}(a, b)\right], \\
\chi_A(a, b, k) &= \frac{G(a, b, k)}{1 + k\tau_S}\left[W_S(a, b) - W_{SA}(a, b)\right],
\end{aligned}$$

and their difference simplifies to

$$\chi_V - \chi_A = \frac{G(a, b, k)}{1 + k\tau_S}\mathcal{H}(a, b),$$

where

$$\mathcal{H}(a, b) = W_{SA}(a, b) - (1 - \varepsilon_V)W_{SV}(a, b). \tag{S6.1}$$

Writing

$$\mathcal{D}(k) = d_V - d_A = \frac{c_V}{1 + k\tau_V} - \frac{c_A}{1 + k\tau_A}, \qquad \mathcal{G}(a, b, k) = G(a, b, k)\,\mathcal{H}(a, b), \tag{S6.2}$$

the total infected fraction at a mixed $V$–$A$ behavioural equilibrium is

$$Q_{VA}(a, b, k) = \frac{d_V - d_A}{\chi_V - \chi_A} = \frac{(1 + k\tau_S)\mathcal{D}(k)}{\mathcal{G}(a, b, k)},$$

that is,

$$Q_{VA}(a, b, k) = \frac{(1 + k\tau_S)\mathcal{D}(k)}{\left[L_S + \dfrac{L_D \exp[-a(-\ln \pi_D)^b]}{1 + k\tau_D}\right] [\exp[-a\{-\ln((1 - \varepsilon_A)\pi_S)\}^b] - (1 - \varepsilon_V) \exp[-a\{-\ln((1 - \varepsilon_V)\pi_S)\}^b]]}. \tag{S6.3}$$

Since $G(a, b, k) > 0$, a biologically admissible mixed $V$–$A$ equilibrium, $Q_{VA} > 0$, requires

$$\mathcal{D}(k)\,\mathcal{H}(a, b) > 0, \tag{S6.4}$$

which is (S5.2) written in terms of $(a, b, k)$.

#### S6.3 Explicit zero-eigenvalue condition

With $A(q)$, $h(q)$, $B(q)$, $C$ and $M(q)$ as defined in Section S5.5, and writing $\Delta_\gamma = \gamma_T - \gamma$, the zero-eigenvalue condition (S5.7) can be written as

$$A(q)h(q)\frac{\nu\varepsilon_V}{(1 - \varepsilon_V)B(q)^2} = \frac{\sigma}{\gamma_T}\Delta_\gamma M(q). \tag{S6.5}$$

The left-hand side of (S6.5) and $M(q)$ are both positive, so a necessary condition for a zero eigenvalue is

$$\Delta_\gamma M(q) > 0,$$

which is equivalent to

$$\gamma_T > \gamma.$$

This holds automatically in the present model, so the zero eigenvalue is determined by the equality (S6.5) alone. Substituting the definitions of $A(q)$, $h(q)$, $B(q)$ and $M(q)$, this equality reads

$$[\gamma + \sigma(1 - q)]\left[1 + \frac{\sigma(1 - q)}{\gamma_T}\right]\frac{\nu\varepsilon_V}{(1 - \varepsilon_V)\left[\beta Q_{VA} + \nu q\right]^2} = \frac{\sigma}{\gamma_T}(\gamma_T - \gamma)\left[\frac{1 + Cq}{\beta Q_{VA} + \nu q} + \frac{1}{\omega}\right]. \tag{S6.6}$$

With $Q_{VA} = Q_{VA}(a, b, k)$ from (S6.3),

$$B(q; a, b, k) = \beta Q_{VA}(a, b, k) + \nu q, \qquad C(a, b, k) = \frac{\nu}{(1 - \varepsilon_V)\beta Q_{VA}(a, b, k)},$$

and the explicit zero-eigenvalue condition becomes

$$\begin{aligned}
&\frac{\nu\varepsilon_V[\gamma + \sigma(1 - q)]\left[1 + \dfrac{\sigma(1 - q)}{\gamma_T}\right]}{(1 - \varepsilon_V)[\beta Q_{VA}(a, b, k) + \nu q]^2} \\
&\qquad = \frac{\sigma}{\gamma_T}(\gamma_T - \gamma)\left[\frac{1 + \dfrac{\nu q}{(1 - \varepsilon_V)\beta Q_{VA}(a, b, k)}}{\beta Q_{VA}(a, b, k) + \nu q} + \frac{1}{\omega}\right].
\end{aligned} \tag{S6.7}$$

Therefore (S6.7) is an explicit equation involving the certainty parameters $a, b$, the celerity parameter $k$, the relative intervention costs, vaccine and antibiotic efficacies, treatment parameters, demographic and epidemiological parameters, and the perceived severity and mortality parameters.

#### S6.4 Summary: conditions for a $V$–$A$ saddle-node

Combining (S5.8) with Sections S6.2 and S6.3, a nondegenerate, biologically admissible saddle-node on the $V$–$A$ face requires

$$\mathcal{D}(k)\mathcal{H}(a, b) > 0,$$

$$\gamma_T > \gamma,$$

$$\mathcal{F}_{VA}(q) = 0 \quad \text{and} \quad \text{equality in (S6.7), for some } q \in (0, 1),$$

$$\frac{d^2 \mathcal{F}_{VA}}{dq^2} \neq 0,$$

with $Q_{VA} = Q_{VA}(a, b, k)$ given by (S6.3). The first condition ensures a positive switching threshold, the second is necessary for the zero eigenvalue, the third locates the fold on the equilibrium branch, and the fourth ensures nondegeneracy. If, in addition, the corresponding disease-free equilibrium satisfies $\mathcal{R}_c < 1$, the resulting saddle-node would provide an endemic equilibrium coexisting with a locally stable disease-free state, the backward-type response described in Section S6.1.

### S7 Effect of relative intervention costs on epidemiological states

In the main text (Section 4.6), we examine how the cost difference between antibiotic treatment and vaccination, $c_A - c_V$, affects the strategy frequencies $x_V$ and $x_A$. Here we show the corresponding equilibrium values of the untreated infected ($I$), treated ($T$) and vaccinated ($V$) individuals across the probability-weighting parameter $a$ and the present-bias parameter $k$, for $c_A - c_V = -0.3, -0.2, -0.1$ (Figure S1) and $c_A - c_V = 0, 0.1, 0.2$ (Figure S2). Both figures use the same colour scale for each variable. The baseline case $c_A - c_V = 0.3$ is shown in Figure 4 of the main text. All other parameters, the initial conditions and the integration time are as in the main text.

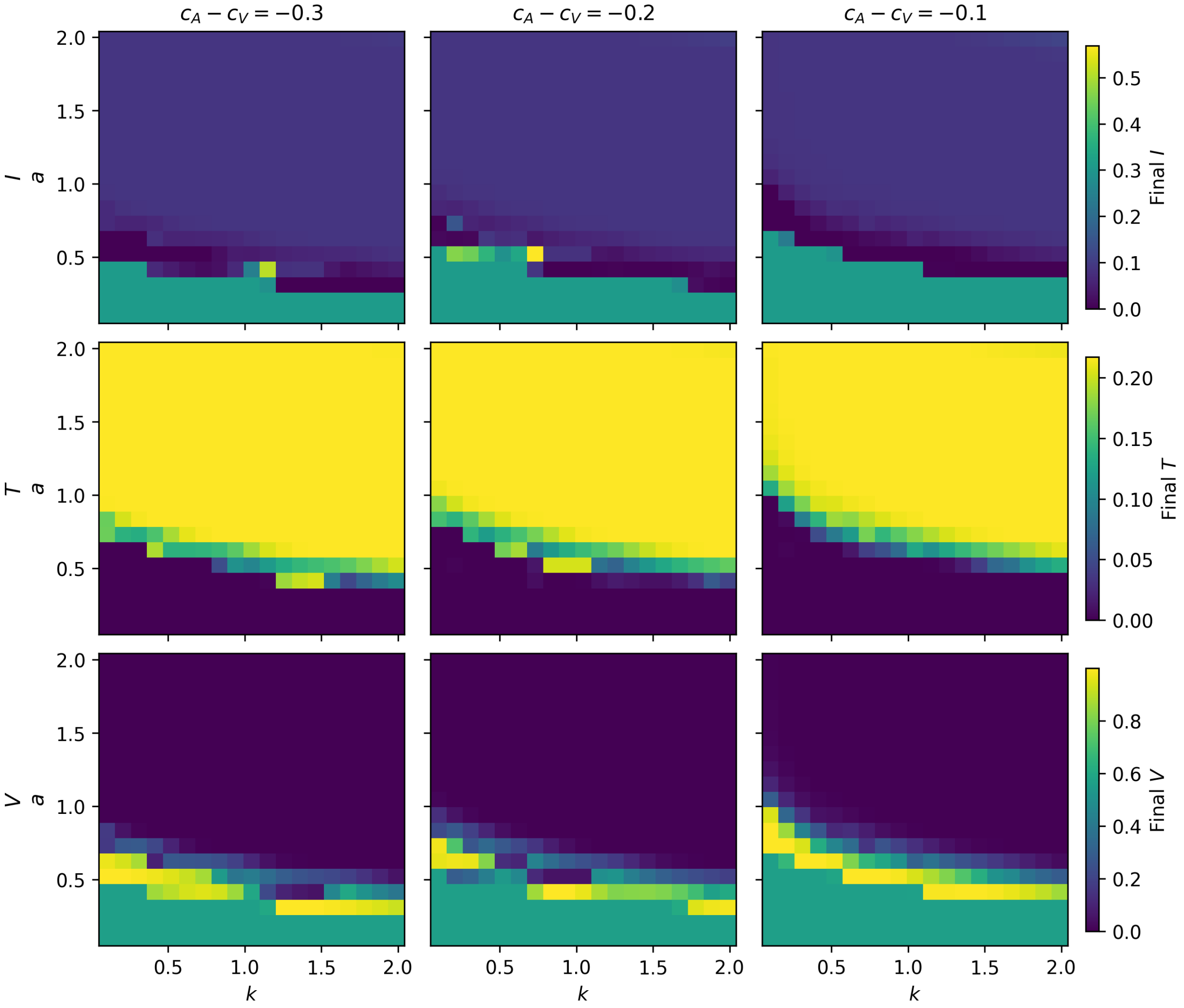


Figure S1: Equilibrium values of untreated infected individuals $I$ (top row), treated individuals $T$ (middle row) and vaccinated individuals $V$ (bottom row) across the probability-weighting parameter $a$ and the present-bias parameter $k$, when antibiotics are cheaper than vaccination: $c_A - c_V = -0.3, -0.2, -0.1$ (columns). Other parameters are given in Table 2 of the main text.

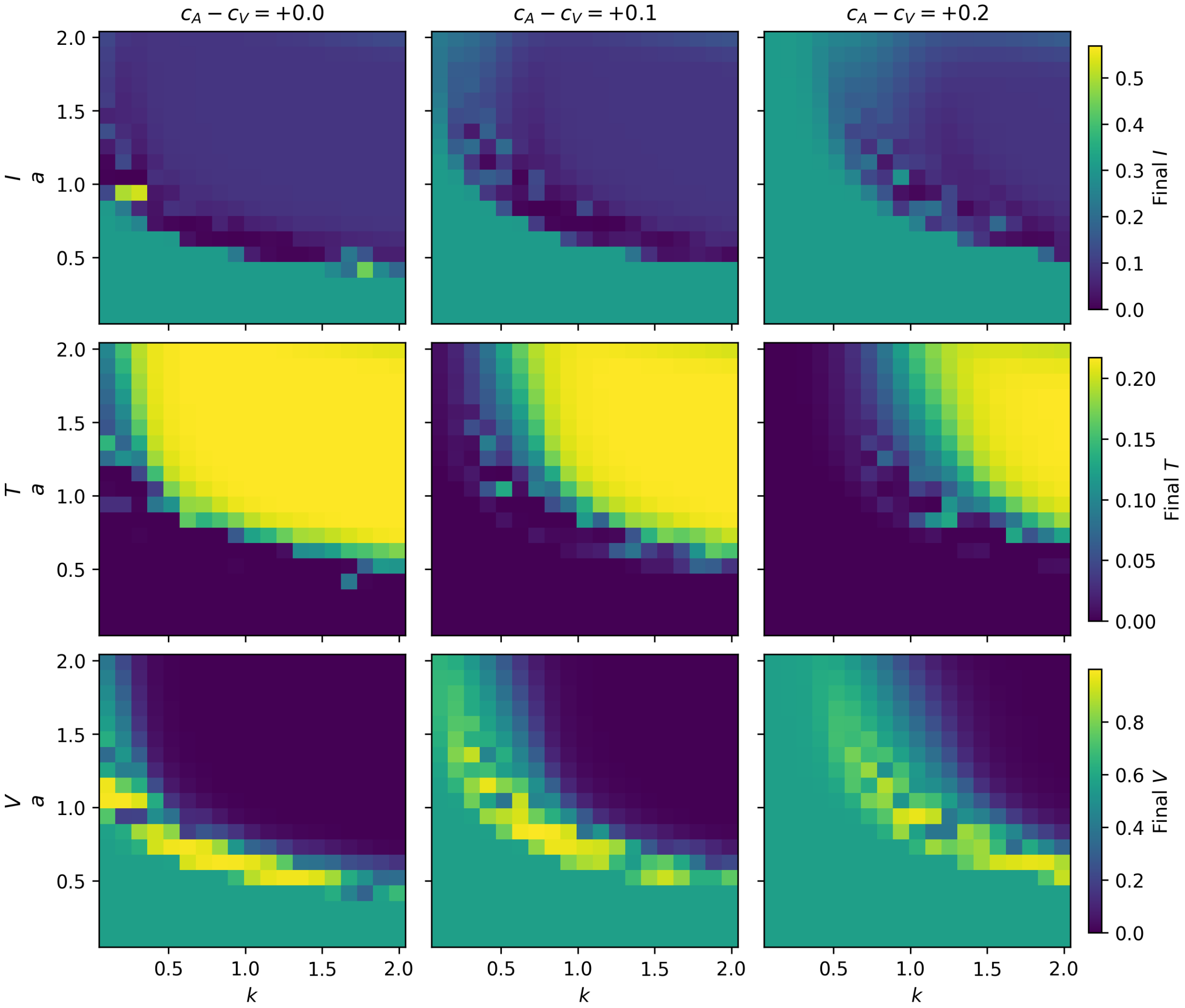


Figure S2: As in Figure S1, for equal costs and antibiotics more costly than vaccination: $c_A - c_V = 0, 0.1, 0.2$ (columns). The case $c_A - c_V = 0.3$ is shown in Figure 4 of the main text. Other parameters are given in Table 2 of the main text.

[3] Edward John Routh. *A Treatise on the Stability of a Given State of Motion*. Macmillan, 1877.

[4] P. van den Driessche and James Watmough. Reproduction numbers and sub-threshold endemic equilibria for compartmental models of disease transmission. *Mathematical Biosciences*, 180(1–2):29–48, 2002. doi: 10.1016/S0025-5564(02)00108-6.
